# Deep Learning of SEEG High-Frequency Oscillations Predicts Postsurgical Seizure Outcomes Best in Lesional Epilepsy

**DOI:** 10.64898/2026.12.16.26370483

**Authors:** Shreya Gupta, Matthew Dicicco, Yihe Chen, Gargi Chakraborti, Liam Knowles, Charles Mikell, Shuang Wang, Richard J. Staba, Jerome Engel, Itzhak Fried, Chengyuan Wu, Petar Djuric, Jennifer Hopp, Yusuf Qwareeq, Valid Rastegar, Mahdi Alizadeh, Michael R. Sperling, Shennan Aibel Weiss

**Author notes:** Corresponding Author: Shennan Aibel Weiss MD, PhD 101 Nicolls Rd HSC12-091 Stony Brook, NY 11794.

## Abstract

**Background and Objectives:** High-frequency oscillations (HFOs) predict post-operative seizure outcome at the group level, yet individual patient-level prognostic data are lacking. We developed and externally validated a deep learning model using HFO and inter-ictal epileptiform spike (IES) features to predict post-operative seizure outcome across demographic, etiological and clinical subgroups.

**Methods:** We analyzed 121 patients (11,842 stereo-EEG [SEEG] contacts) with drug-resistant focal epilepsy undergoing surgery at 3 centers. Two 3-branch convolutional neural networks (CNNs) fused 39 contact-level non-REM sleep HFO/IES features, 3 stereotactic coordinates, patient-level HFO/IES statistics, and resection status to predict persistent post-operative seizures (Engel II–IV) via 5-fold cross-validation (CV; N=121) or external validation (China, N=72; US, N=49). Subgroup comparisons used unpaired DeLong *z*-tests for AUROC and two-sample stratified bootstrap tests for standardized area under the precision-recall curve (AUPRC) gain and contingency metrics, alongside SHapley Additive exPlanations (SHAP) and sampling analyses.

**Results:** Fifty-three patients (43.8%) had persistent seizures. In 5-fold cross-validation (CV), the model predicting non-seizure freedom achieved an AUROC of 0.688 [95% CI 0.586–0.780], AUPRC of 0.669, class-weight–corrected O/E of 0.98 [0.80–1.20], and calibration slope of 0.47 [0.20–0.74]. In geographic external validation, the model achieved an AUROC of 0.695 [0.538– 0.833] and an AUPRC of 0.717. Model performance was highest in patients with MRI-visible or pathology-confirmed lesions. In 5-fold CV, MRI-lesional cases (N=70 vs. 51) yielded higher AUPRC (0.792 vs. 0.540, p=0.032) and F1 (0.725 vs. 0.485, p=0.030), while combined-lesional cases (N=90 vs. 31) showed higher specificity (0.940 vs. 0.278, p=0.007) and positive predictive value (PPV; 0.864 vs. 0.500, p=0.042). Five-fold CV performance was also higher in patients with malformations of cortical development (accuracy 0.792 vs. 0.647, p=0.048) and mesial temporal sclerosis (F1 0.857 vs. 0.595, p=0.023). Similarly, in geographic external validation, the CNN performed best in MRI-lesional cases (N=27 vs. 22), with higher AUPRC (0.920 vs. 0.420, p=0.01) and F1 score (0.890 vs. 0.462, p=0.003).

**Discussion:** Deep learning using HFO/IES features to predict post-operative seizure outcome achieves geographic external validation and performs most accurately in MRI-lesional and pathology-confirmed lesional epilepsy, indicating these biomarkers best delineate structurally anchored epileptogenic networks.

**Take Home Points:**

1. Deep learning of interictal sleep stereo-EEG high-frequency oscillations and spikes predicts postoperative seizure recurrence and generalizes across international epilepsy surgery centers.
2. Prognostic performance is substantially higher in MRI-visible and pathology-confirmed lesional epilepsies than in non-lesional cases, where epileptogenic networks are often diffuse or undersampled.
3. Explainable AI attributions show that resecting contacts enriched in high-power ripples— and delta-wave–coupled ripples in cortical dysplasia—drives predictions toward postoperative seizure freedom.
4. Classification accuracy is independent of sleep recording duration and implanted contact count, ruling out confounding from routine clinical stereo-EEG sampling differences.
5. Sub-unity calibration slopes and institutional outcome-rate differences require local intercept updating (plus slope recalibration in larger cohorts) and prospective human-in-the-loop clinical trials.

## Introduction

Postoperative seizure freedom following stereoelectroencephalography (SEEG)-guided epilepsy surgery remains suboptimal^1^ and achieving seizure freedom is critical for improving quality of life^2,3^. The epileptogenic zone (EZ) is the hypothetical region of cortex necessary and sufficient for seizure generation^4^. While high-frequency oscillations (HFOs), particularly fast ripples, show significant promise as biomarkers for delineating the EZ in individual patients^5–9^, conflicting evidence^10^ and recent prospective trials^1^^1^ have raised questions about the clinical utility of simple measures of HFOs alone. However, combining many quantitative HFO and inter-ictal epileptiform spike (IES) features with machine learning (ML)^1^^2–14^ offers a powerful new paradigm to overcome the limitations of conventional single-metric analyses, refine surgical planning, and more accurately predict postoperative outcomes^15^.

Convolutional neural networks (CNNs) utilize hierarchical, learnable filters to automatically extract complex local and spatial patterns from high-dimensional neurophysiological data. In this retrospective study, the CNN serves a prognostic role by analyzing and comparing pre-surgical HFO features within the resected tissue against those in the spared regions to predict postoperative seizure outcomes. Should this approach be validated, the model can be applied to patients with drug-resistant focal epilepsy undergoing invasive SEEG monitoring, providing epileptologists and neurosurgeons with quantitative risk and benefit assessments of proposed resection plans during multidisciplinary surgical conferences.

Although prior group-level studies suggest that HFOs localize the EZ across diverse cohorts^16–19^, it remains unestablished whether HFO-based predictions generalize equitably at the single-patient level or whether sociodemographic, clinical, etiological, and institutional and geographic disparities impact model performance. Accordingly, the objective of this study was to develop and both internally and geographically externally validate a three-branch CNN using SEEG-derived HFO features to classify postoperative non-seizure freedom, and to evaluate its discrimination, calibration, and algorithmic fairness across many demographic, clinical, and etiological subgroups.

## Methods

### Study Design and Patient Selection

This study is reported in accordance with the Transparent Reporting of a Multivariable Prediction Model for Individual Prognosis or Diagnosis–Artificial Intelligence (TRIPOD+AI) statement for prediction model development and evaluation^20^. This retrospective, multicenter cohort study utilized a convenience sample of 121 patients with drug-resistant focal epilepsy evaluated with stereoelectroencephalography (SEEG) across three tertiary epilepsy centers: the University of California, Los Angeles (UCLA; n = 7, 2014–2018), Thomas Jefferson University (TJU; n = 42, 2016–2018 and 2019–2024), and Zhejiang University (ZJU; n = 72, 2019–2024). Because the study required highly specific multimodal neuroimaging and neurophysiological data, the eligible pool of shared cases was restricted, necessitating a convenience sampling approach rather than strict consecutive enrollment. The final sample size (N = 121) represents the maximum number of available patients meeting all inclusion criteria across the development and external validation cohorts.

### Eligibility Criteria

Patient selection followed a two-stage attrition process. In the first stage (institutional-level exclusions), source institutions excluded cases prior to data sharing due to archival limitations, missing neuroimaging or neurophysiological elements, or incomplete retrospective registries. In the second stage (study-level exclusions), the central analysis team applied strict inclusion criteria: (1) adequate pre-implantation MRI and post-implantation CT for stereotactic contact localization; (2) subsequent open surgical resection or laser interstitial thermal therapy (LITT); (3) adequate post-operative MRI defining surgical cavity margins; (4) at least 30 minutes of artifact-free non-rapid eye movement (NREM) sleep intracranial EEG sampled at 2,000 Hz, recorded more than 48 hours post-implantation; and (5) ≥18 months of post-operative clinical follow-up. Exclusion criteria comprised the implantation of neurostimulation devices (e.g., RNS/VNS) alone or concurrently with tissue resection/ablation, corpus callosotomy, multiple sub-pial transections, and radio-frequency ablation unless followed by a corresponding resection, surgical complications (e.g., hemorrhage or infection), and status epilepticus during the SEEG evaluation.

### Clinical and Demographic Variables

Demographic characteristics abstracted for analysis included sex and age (categorized as adult [≥21 years] vs. pediatric [<21 years]). Etiological variables were evaluated using both a strict MRI-based lesional status (including prior resections/ablations but excluding non-specific T2/FLAIR signals) and a comprehensive lesional status established by brain MRI and/or pathological examination of resected tissue. The presence of mesial temporal sclerosis (MTS) and malformation of cortical development (MCD) were also recorded, with both diagnoses established via neuroimaging, surgical pathology, or a combination of both. Clinical variables included seizure onset zone (SOZ) localization (mesial-temporal, mesial-temporal and neocortical, or exclusively neocortical), surgery type (open resection vs. LITT), and surgical history (initial surgery vs. reoperation).

### Standard Protocol Approvals, Registrations, and Patient Consents

All patients gave verbal and written informed consent prior to participating in this research, which was approved by the institutional review boards of UCLA (IRB # 10-001452), TJU (IRB # 21E.122), and ZJU (IRB # IR2022189). Eligible patients were identified through queries of pre-existing clinical databases. The sharing and secondary analysis of this de-identified data at Stony Brook University was deemed IRB exempt (IRB # 2024-00345). All procedures adhered to the relevant institutional guidelines and regulations. This retrospective observational study was not registered in a public clinical trial registry, and no formal study protocol was prepared.

### SEEG Implantation and Recording

For each patient, clinical intracranial EEG (iEEG) was acquired from 8 to 16 depth electrodes (each with 7–16 contacts)—manufactured by Ad-Tech Medical Instrument Corp. (Oak Creek, WI, USA; UCLA), PMT Corporation (Chanhassen, MN, USA; TJU), or HKHS (Beijing, China; ZJU)—using a 256-channel Nihon-Kohden JE-120 monitoring system (Nihon-Kohden America, Foothill Ranch, CA, USA) at UCLA, TJU, and ZJU. Data were recorded with a bandwidth of 0.1–600 Hz and a sampling rate of 2,000 Hz. The referencing scheme was site-dependent: recordings at UCLA were referenced to a scalp electrode at position Fz, whereas TJU and ZJU recordings were referenced to an electrode contact located in white matter.

### HFO Detection, Categorization, and Quantification

For analysis, 60–200-minute segments of iEEG data, recorded two and/or three days post-implantation, were selected from periods of NREM sleep characterized by high-amplitude delta-frequency slow waves. HFOs were automatically detected from the NREM sleep data using previously validated methods (https://github.com/shenweiss)^21–25^ implemented in MATLAB™ (eMethods 1-2). HFO detection was performed blinded and independently of clinical patient characteristics or surgical outcomes. Each detected HFO was categorized and quantified, yielding metrics for 39 distinct neurophysiological HFO and inter-ictal epileptiform spike (i.e., IES) features per contact (eMethods 1-2). Following automated detection, all putative events were visually reviewed in Natus™ Brain Quick™ (Venice, Italy). This semi-automated analysis examined the annotated recordings in 10-minute blocks; blocks contaminated by arousals associated with muscle artifact and decreased slow waves were excluded from further analysis.

### Defining SEEG Contacts Within the Resected Region

For UCLA and TJU patients, pre-implantation and post-resection/ablation T1-weighted MRIs and post-implantation SEEG CTs were co-registered and normalized to Montreal Neurological Institute (MNI) space using Advanced Normalization Tools (ANTs)^26^ within a custom neuroimaging pipeline (https://github.com/pennmem/neurorad_pipeline) under neuroradiologist supervision. Contacts were localized in MNI space and manually identified within the resection or ablation cavity using ITK-SNAP. For ZJU patients, MRI-CT co-registration, MNI normalization, and resected contact identification were conducted in Brainstorm (https://neuroimage.usc.edu/brainstorm/) using the maff8 function. The binary labeling of resected/ablated contacts (1 = resected/ablated, 0 = unresected) was performed by an expert blinded to post-operative seizure outcome.

### Post-Operative Seizure Outcome

Surgical decisions were guided by standard clinical non-invasive and intracranial evaluations. Board-certified neurologists and neurosurgeons were blinded to the HFO measures analyzed in this study both during surgical planning and when assessing post-operative seizure outcomes using the Engel classification at ≥18 months following resection or ablation. For model training and evaluation, the primary outcome was dichotomized as post-operative seizure freedom (Engel class I, coded as 0) versus persistent post-operative seizures (non-seizure freedom, Engel classes II–IV, coded as 1).

### Three-Branch Convolutional Neural Network Architecture, Validation, and Statistical Evaluation

We developed a three-branch convolutional neural network (CNN) framework to predict postoperative seizure outcomes^27^. Given differences in predictive performance across validation settings, two architectural variants were selected for internal cross-validation and external validation, respectively. Both models share the same fundamental architecture but differ in their patient-level feature representations and convolutional configurations. Branch 1 processes 43 contact-level predictors (3 normalized MNI-space stereotaxic coordinates, 39 neurophysiological HFO/IES features, and 1 binary resection indicator) through two 1D convolutional layers with ReLU activation, spatial dropout, and an attention mechanism that learns the relative importance of individual contacts. Branch 2 processes derived patient-level features, while Branch 3 incorporates three measures of resection extent (total contacts, resected contacts, and fraction resected). The three branch outputs are concatenated into a dropout-regularized dense layer with sigmoid activation, yielding the probability of postoperative non-seizure freedom (Engel II–IV).

For internal cross-validation, Branch 2 incorporates 129 features derived from contact-level means, standard deviations, resected-contact means, and resection extent measures. For external validation, these predictors were replaced with 39 feature-specific resection ratios, calculated by dividing the sum of each neurophysiological feature across resected contacts by its sum across all contacts. This representation emphasizes the relationship between neurophysiological abnormalities and their surgical removal. The external model additionally incorporates inter-electrode padding and independently tunable convolutional kernel sizes to better characterize within-electrode relationships (eMethods 3).

Both models were trained using the Adam optimizer (batch size = 8, maximum 50 epochs) and class-weighted binary cross-entropy loss. Hyperparameters and training duration were optimized using a custom algorithm maximizing pooled out-of-fold AUROC. Internal validation utilized nested five-fold cross-validation across the entire cohort (N = 121), with three-fold hyperparameter optimization within each training partition. The external model was optimized using five-fold cross-validation within the ZJU cohort (N = 72), subsequently trained on this entire cohort, and evaluated on the TJU and UCLA cohorts (N = 49).

To reduce variability across training runs, predicted probabilities were averaged across 10 independent random seeds. Binary seizure outcome predictions were obtained using probability thresholds selected by maximizing Youden’s J (J = Sensitivity + Specificity − 1). Thresholds were initially determined within the respective training cohorts and applied to held-out patients. Additional exploratory analyses assessed classification performance using thresholds retrospectively optimized against observed outcomes in the evaluation cohorts. Uncertainty in ensemble performance estimates was quantified using 95% CIs obtained through 2,000-iteration stratified patient-level bootstrapping (eMethods 4).

Ten-seed CNN ensemble probability calibration for postsurgical seizure failure (Engel class > I) was evaluated in internal 5-fold cross-validation (N = 121) and geographic external validation (ZJU-trained [N = 72], US-tested without retraining [N = 49]) via O/E (Riley CIs), logistic intercept and slope (Wald CIs), Brier and scaled Brier scores, and 3-knot restricted cubic splines (2,000-bootstrap CIs) across unadjusted, pre-ensemble class-weight-corrected, and external-only ZJU out-of-fold intercept-only and intercept-plus-slope recalibrated probabilities (eMethods 5)^20,28–31^. SHapley Additive exPlanations (SHAP) analysis was performed across all 39 HFO/IES features by combining Branches 1 and 2 to quantify each biomarker’s marginal contribution to the predicted log-odds of seizure outcome across clinical subgroups (eMethods 6).

### Statistical Analysis

We performed an exploratory analysis of model robustness across demographic, etiological, and clinical strata, accounting for correlated measures across overlapping subgroups. Between-subgroup differences in discrimination (AUROC; supplemented by unpaired two-sample DeLong tests [eMethods 4]), standardized baseline prevalence-adjusted precision-recall gain (ΔGain = [(AUPRC1 − π1)/(1 − π1)] − [(AUPRC2 − π2)/(1 − π2)]), and threshold-dependent classification metrics (accuracy, sensitivity, specificity, PPV, NPV, and F1-score) were evaluated using 2,000-iteration non-parametric stratified patient-level bootstrap resampling to derive 95% confidence intervals and two-sided empirical p-values (eMethods 4).

Potential confounding effects of temporal and spatial sampling on CNN classification accuracy (N = 121) were evaluated using binomial generalized linear models (logit link). Temporal sampling was modeled sequentially via multiplicative interaction (logit(correct) ∼ 1 + number of 10 minute blocks of iEEG × number of nights of recording), additive main-effects, and univariate duration models. Spatial sampling was assessed against implanted contact counts using univariate logistic regression (logit(correct) ∼ 1 + electrode) and two-sided Wilcoxon rank-sum tests (eMethods 7).

To identify neurophysiological phenotypes across the demographic, etiologic, and clinical subgroups patient-level signed SHAP values across all 39 HFO/IES features were converted to fractional tied ranks and analyzed via multivariable rank regression controlling for classification accuracy and surgical outcome (SHAP_Rank ∼ Etiology × Correct + Outcome and additive main-effects models; eMethods 6)^32^. The HFO/IES biomarkers were compared across subgroups using one-way ANOVA/Kruskal–Wallis tests and pairwise Welch t-tests/Mann–Whitney U tests, with Benjamini–Hochberg false discovery rate (FDR) correction (q < 0.05; eMethods 6).

### Data Availability

De-identified feature matrices, trained CNN model weights, and custom analysis scripts are available from the corresponding author upon reasonable request. The automated HFO detection software suite (https://github.com/shenweiss) and neuroimaging coregistration pipeline (https://github.com/pennmem/neurorad_pipeline) are publicly available on GitHub.

#### Patient and Public Involvement

Patients and the public were not involved in the design, conduct, reporting, or dissemination plans of this research.

## Results

Following two-stage eligibility screening, the final analytic cohort comprised 121 patients with complete multimodal data (UCLA: *n* = 7; TJU: *n* = 42; ZJU: *n* = 72; Table 1, Table e1). Pre-assembly institutional and central exclusion counts were not systematically recorded across sites. Across a median follow-up of 27 months (IQR 21–47 months), 68 patients (56.2%) achieved postsurgical seizure freedom (Engel Class I) and 53 (43.8%) experienced recurrent seizures (Engel Class II–IV). Baseline demographic, clinical, and etiologic characteristics stratified by outcome and source institution are detailed in Table 1 and Table e2. Across the 121 included patients, we analyzed HFOs and interictal epileptiform spikes (IES) from 11,842 SEEG contacts (median 99 [IQR 79–117] total and 17 [IQR 10–27] resected contacts per patient). None of the patients had all HFOs/IES completely resected.

**Table 1:** Patient Characteristics. Abbreviations: TJU = Thomas Jefferson University; UCLA = University of California, Los Angeles; ZJU = Zhejiang University; LITT = laser interstitial thermal therapy; MCD = malformation of cortical development; MTS = mesial-temporal sclerosis; SOZ = seizure onset zone. **Note:** Engel > 3 outcomes indicate no worthwhile improvement.

| **Characteristic** | **Total Cohort, n (%)** | **Engel > 1, n (%)** | **Engel > 3, n (%)** |
|---|---|---|---|
| **Entire Cohort (All Patients)** | **121 (100.0%)** | **53 (43.8%)** | **20 (16.5%)** |
| **Dataset/Site** |  |  |  |
| UCLA | 7 (5.8%) | 4 (57.1%) | 2 (28.6%) |
| TJU | 42 (34.7%) | 21 (50.0%) | 10 (23.8%) |
| ZJU | 72 (59.5%) | 28 (38.9%) | 8 (11.1%) |
| **Sex** |  |  |  |
| Female | 66 (54.5%) | 30 (45.5%) | 9 (13.6%) |
| Male | 55 (45.5%) | 23 (41.8%) | 11 (20.0%) |
| **Age** |  |  |  |
| Adult (≥21 y/o) | 89 (73.6%) | 47 (52.8%) | 18 (20.2%) |
| Pediatric (<21 y/o) | 32 (26.4%) | 6 (18.8%) | 2 (6.2%) |
| **Lesional status (MRI only)** |  |  |  |
| Non-lesional | 51 (42.1%) | 20 (39.2%) | 7 (13.7%) |
| Lesional | 70 (57.9%) | 33 (47.1%) | 13 (18.6%) |
| **Lesional status** |  |  |  |
| Non-lesional | 31 (25.6%) | 13 (41.9%) | 4 (12.9%) |
| Lesional | 90 (74.4%) | 40 (44.4%) | 16 (17.8%) |
| **Seizure onset zone** |  |  |  |
| Mesial-temporal | 45 (37.2%) | 13 (28.9%) | 1 (2.2%) |
| Mesial-temporal & neocortical | 14 (11.6%) | 8 (57.1%) | 6 (42.9%) |
| Neocortical | 62 (51.2%) | 32 (51.6%) | 13 (21.0%) |
| **Surgery type** |  |  |  |
| Resection | 107 (88.4%) | 41 (38.3%) | 16 (15.0%) |
| LITT | 14 (11.6%) | 12 (85.7%) | 4 (28.6%) |
| **Surgery history** |  |  |  |
| Initial surgery | 108 (89.3%) | 43 (39.8%) | 15 (13.9%) |
| Reoperation | 13 (10.7%) | 10 (76.9%) | 5 (38.5%) |
| **Mesial-temporal sclerosis** |  |  |  |
| No MTS | 106 (87.6%) | 46 (43.4%) | 19 (17.9%) |
| MTS present | 15 (12.4%) | 7 (46.7%) | 1 (6.7%) |
| **Malformation of cortical development** |  |  |  |
| No MCD | 68 (56.2%) | 32 (47.1%) | 12 (17.6%) |
| MCD present | 53 (43.8%) | 21 (39.6%) | 8 (15.1%) |

### Overall Model Discrimination, Generalizability, and Calibration

Across the 121-patient multicenter cohort, the three-branch CNN achieved an overall AUROC of 0.688 (95% CI 0.586–0.780) in stratified 5-fold CV (Figure 1A, Table 2). In geographic external validation—training on the Chinese cohort (n = 72) and evaluating on the United States cohort (n = 49)—the model maintained comparable discrimination, yielding an AUROC of 0.695 (95% CI 0.538–0.833; Figure 1B, Table 3); these results were superior to point estimates generated by a support vector machine approach (eMethods 3). In 5-fold CV (O = 53 [43.8%]), class-weight correction achieved calibration-in-the-large close to the ideal value (O/E = 0.98), but the calibration slope of 0.47 [0.20–0.74] indicated that the predicted probabilities were substantially too extreme. In external US validation (O = 25 [51.0%]), unadjusted probabilities had a calibration slope close to unity (0.82 [0.09–1.56]) with modest under-prediction of failure risk (O/E = 1.19 [0.90–1.56]; intercept 0.38; Brier score 0.231). Neither class-weight correction nor logistic recalibration on ZJU out-of-fold predictions improved external calibration (O/E 1.29– 1.45; eMethods 5; eResults 1; Figure e1; Table e3).

**Figure 1.**
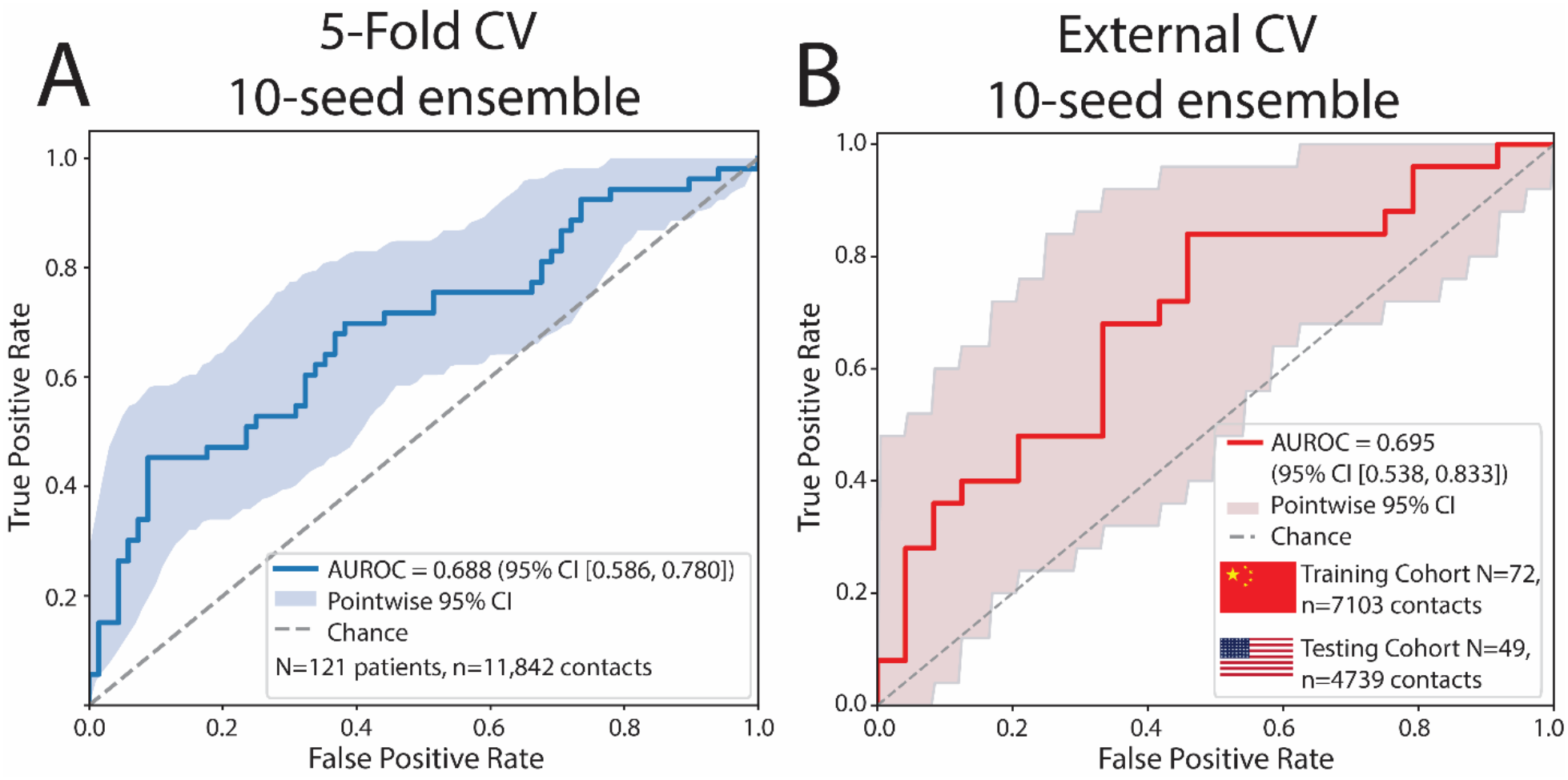
Internal 5-fold cross-validation and geographic external validation of the 3-branch CNN models. (A) ROC curve (blue line) and pointwise 95% CI (shaded) for the CNN model (5-fold CV, 10-seed ensemble) across the full multicenter cohort (N = 121 patients, n = 11,842 contacts; dashed line = chance). The CNN yielded an AUROC of 0.688 (95% CI 0.586–0.780) and AUPRC of 0.669 (0.564–0.777); at the post-hoc Youden’s J threshold, accuracy was 0.711 (0.628–0.785), sensitivity 0.453 (0.340–0.811), specificity 0.912 (0.574–0.971), PPV 0.800 (0.565–0.926), NPV 0.681 (0.642–0.815), and F1-score 0.578 (0.476–0.721). (B) Geographic external validation ROC curve (red line) and pointwise 95% CI (shaded) for the 10-seed ensemble trained on the Chinese cohort (ZJU: N = 72 patients, n = 7,103 contacts) and tested on the US cohort (UCLA and TJU: N = 49 patients, n = 4,739 contacts). The model achieved an AUROC of 0.695 (95% CI 0.538–0.833) and AUPRC of 0.717 (0.580–0.858); using a locked developmental Youden’s J threshold, accuracy was 0.694 (0.612– 0.816), sensitivity 0.84 (0.32–0.96), specificity 0.54 (0.417–1.00), PPV 0.656 (0.594–1.0), NPV 0.765 (0.571–0.938), and F1-score 0.737 (0.471–0.833).

**Table 2.** Exploratory analysis of classification performance of the 5-Fold cross-validated 3-branch CNN model across demographic, etiologic, and clinical subgroups (N = 121 Patients). Abbreviations & Methods: AUROC = area under the receiver operating characteristic curve; AUPRC = area under the precision-recall curve; CI = confidence interval; CNN = convolutional neural network; LITT = laser interstitial thermal therapy; MCD = malformation of cortical development; MT = mesial temporal; MTS = mesial temporal sclerosis; NPV = negative predictive value; PPV = positive predictive value; SEEG = stereoelectroencephalography; SOZ = seizure onset zone; TJU = Thomas Jefferson University; UCLA = University of California, Los Angeles; ZJU = Zhejiang University. Values represent point estimates and 95% stratified bootstrap CIs (B = 2,000 resamples) from 5-fold out-of-fold cross-validation of the 10-seed ensemble 3-branch CNN model (N = 121 patients, n = 11,842 SEEG contacts). Contingency metrics were evaluated at within-subgroup post-hoc Youden index thresholds. Between-group comparisons used the unpaired DeLong z-test for AUROC (none reached p < 0.05) and two-tailed two-sample stratified bootstrap tests for standardized prevalence-adjusted AUPRC gain [(AUPRC − π)/(1 − π)], where π is subgroup baseline prevalence and contingency metrics, with 3-way Bonferroni adjustment for 3-level variables (Center and SOZ). Statistical Significance: * p < 0.05; † p < 0.01 (Bonferroni-adjusted for 3-level variables). Significant pairwise differences: (1) Age (Adult vs. Pediatric): NPV († p = 0.0035); (2) MRI Lesional Status (non-lesional vs. lesional): AUPRC (* p = 0.0320) and F1 (* p = 0.0295); (3) Combined Lesional Status (non-lesional vs. lesional on MRI/pathology): Sensitivity (* p = 0.0425), Specificity († p = 0.0065), PPV (* p = 0.0415), and NPV († p = 0.0080); (4) SOZ: MT vs. MT + neocortical PPV (* p = 0.0285) and MT vs. Neocortical NPV (* p = 0.0315); (5) Surgery (Resection vs. LITT): AUPRC (* p = 0.0410), PPV († p = 0.0095), NPV (* p = 0.0415), and F1 (* p = 0.0120); (6) Reoperation (Initial surgery vs. Reoperation): AUPRC († p = 0.0065), PPV (* p = 0.0135), and F1 (* p = 0.0155); (7) MTS (No MTS vs. MTS): Sensitivity (* p = 0.0340) and F1 (* p = 0.0230); and (8) MCD (No MCD vs. MCD): Accuracy (* p = 0.0480).

| **Stratification** | **Subgroup<br>(N patients, n contacts)** | **AUROC<br>[95% CI]** | **AUPRC<br>[95% CI]** | **Accuracy<br>[95% CI]** | **Sensitivity<br>[95% CI]** | **Specificity<br>[95% CI]** | **PPV<br>[95% CI]** | **NPV<br>[95% CI]** | **F1 Score<br>[95% CI]** |
|---|---|---|---|---|---|---|---|---|---|
| **Overall** | **All patients (N=121, n=11,842)** | **0.688<br>[0.586, 0.780]** | **0.669<br>[0.564, 0.777]** | **0.711<br>[0.628, 0.785]** | **0.453<br>[0.340, 0.811]** | **0.912<br>[0.574, 0.971]** | **0.800<br>[0.565, 0.926]** | **0.681<br>[0.642, 0.815]** | **0.578<br>[0.476, 0.721]** |
| **Center** | UCLA (N=7, n=330) | 0.333<br>[0.000, 0.833] | 0.543<br>[0.451, 0.900] | 0.571<br>[0.571, 0.857] | 0.750<br>[0.250, 1.000] | 0.333<br>[0.000, 1.000] | 0.600<br>[0.571, 1.000] | 0.500<br>[0.500, 1.000] | 0.667<br>[0.400, 0.889] |
|  | TJU (N=42, n=4,409) | 0.635<br>[0.454, 0.810] | 0.722<br>[0.578, 0.863] | 0.691<br>[0.595, 0.833] | 0.524<br>[0.238, 0.810] | 0.857<br>[0.619, 1.000] | 0.786<br>[0.625, 1.000] | 0.643<br>[0.553, 0.810] | 0.629<br>[0.370, 0.811] |
|  | ZJU (N=72, n=7,103) | 0.747<br>[0.623, 0.857] | 0.668<br>[0.532, 0.825] | 0.708<br>[0.639, 0.833] | 0.786<br>[0.393, 0.929] | 0.659<br>[0.523, 0.977] | 0.595<br>[0.522, 0.941] | 0.829<br>[0.710, 0.941] | 0.677<br>[0.533, 0.792] |
| **Age** | Adult (21+) (N=89, n=8,922) | 0.715<br>[0.597, 0.816] | 0.769<br>[0.673, 0.857] | 0.674<br>[0.629, 0.798] | 0.447<br>[0.362, 0.872] | 0.929<br>[0.548, 0.976] | 0.875<br>[0.654, 0.963] | **0.600<br>[0.567, 0.810]<sup>†</sup>** | 0.592<br>[0.522, 0.800] |
|  | Pediatric (<21) (N=32, n=2,920) | 0.615<br>[0.288, 0.904] | 0.445<br>[0.191, 0.793] | 0.812<br>[0.375, 0.938] | 0.500<br>[0.167, 1.000] | 0.885<br>[0.231, 1.000] | 0.500<br>[0.208, 1.000] | **0.885<br>[0.833, 1.000]<sup>†</sup>** | 0.500<br>[0.267, 0.800] |
| **Sex** | Female (N=66, n=6,360) | 0.610<br>[0.470, 0.755] | 0.622<br>[0.501, 0.771] | 0.667<br>[0.576, 0.773] | 0.400<br>[0.233, 0.867] | 0.889<br>[0.389, 0.972] | 0.750<br>[0.526, 0.945] | 0.640<br>[0.591, 0.818] | 0.522<br>[0.368, 0.720] |
|  | Male (N=55, n=5,482) | 0.776<br>[0.651, 0.891] | 0.753<br>[0.620, 0.887] | 0.746<br>[0.673, 0.873] | 0.739<br>[0.435, 1.000] | 0.750<br>[0.438, 1.000] | 0.680<br>[0.561, 1.000] | 0.800<br>[0.705, 1.000] | 0.708<br>[0.588, 0.844] |
| **MRI lesional** | MRI non-lesional (N=51, n=5,216) | 0.610<br>[0.447, 0.766] | **0.540<br>[0.410, 0.739]<sup>\*</sup>** | 0.667<br>[0.490, 0.784] | 0.400<br>[0.300, 1.000] | 0.839<br>[0.194, 0.968] | 0.615<br>[0.435, 0.909] | 0.684<br>[0.667, 1.000] | **0.485<br>[0.414, 0.706]<sup>\*</sup>** |
|  | MRI lesional (N=70, n=6,626) | 0.751<br>[0.626, 0.862] | **0.792<br>[0.688, 0.884]<sup>\*</sup>** | 0.729<br>[0.671, 0.843] | 0.758<br>[0.394, 0.909] | 0.703<br>[0.595, 1.000] | 0.694<br>[0.643, 1.000] | 0.765<br>[0.638, 0.889] | **0.725<br>[0.533, 0.833]<sup>\*</sup>** |
| **Lesional (MRI and/or pathology)** | Non-lesional (N=31, n=3,258) | 0.573<br>[0.346, 0.778] | 0.538<br>[0.385, 0.773] | 0.581<br>[0.516, 0.806] | **1.000<br>[0.308, 1.000]<sup>\*</sup>** | **0.278<br>[0.167, 1.000]<sup>†</sup>** | **0.500<br>[0.464, 1.000]<sup>\*</sup>** | **1.000<br>[0.640, 1.000]<sup>†</sup>** | 0.667<br>[0.421, 0.765] |
|  | Lesional (N=90, n=8,584) | 0.731<br>[0.617, 0.834] | 0.742<br>[0.641, 0.842] | 0.733<br>[0.656, 0.811] | **0.475<br>[0.375, 0.900]<sup>\*</sup>** | **0.940<br>[0.540, 1.000]<sup>†</sup>** | **0.864<br>[0.588, 1.000]<sup>\*</sup>** | **0.691<br>[0.652, 0.884]<sup>†</sup>** | 0.613<br>[0.517, 0.788] |
| **SOZ** | Mesial temporal (N=45, n=4,599) | 0.731<br>[0.565, 0.877] | 0.490<br>[0.356, 0.785] | 0.756<br>[0.511, 0.889] | 0.615<br>[0.462, 1.000] | 0.812<br>[0.312, 0.969] | **0.571<br>[0.371, 0.846]<sup>\*</sup>** | **0.839<br>[0.800, 1.000]<sup>\*</sup>** | 0.593<br>[0.500, 0.800] |
|  | MT + neocortical (N=14, n=1,293) | 0.667<br>[0.354, 0.917] | 0.815<br>[0.645, 0.958] | 0.714<br>[0.571, 0.929] | 0.500<br>[0.250, 1.000] | 1.000<br>[0.500, 1.000] | **1.000<br>[0.700, 1.000]<sup>\*</sup>** | 0.600<br>[0.500, 1.000] | 0.667<br>[0.400, 0.933] |
|  | Neocortical (N=62, n=5,950) | 0.653<br>[0.510, 0.778] | 0.708<br>[0.589, 0.832] | 0.694<br>[0.597, 0.790] | 0.531<br>[0.312, 0.812] | 0.867<br>[0.567, 1.000] | 0.809<br>[0.657, 1.000] | **0.634<br>[0.558, 0.762]<sup>\*</sup>** | 0.641<br>[0.465, 0.776] |
| **Surgery** | Resection (N=107, n=10,473) | 0.682<br>[0.580, 0.786] | **0.602<br>[0.493, 0.745]<sup>\*</sup>** | 0.729<br>[0.617, 0.794] | 0.439<br>[0.341, 0.854] | 0.909<br>[0.545, 0.970] | **0.750<br>[0.500, 0.900]<sup>†</sup>** | **0.723<br>[0.692, 0.864]<sup>\*</sup>** | **0.554<br>[0.467, 0.712]<sup>\*</sup>** |
|  | LITT (N=14, n=1,369) | 0.750<br>[0.500, 1.000] | **0.961<br>[0.916, 1.000]<sup>\*</sup>** | 0.786<br>[0.571, 1.000] | 0.750<br>[0.500, 1.000] | 1.000<br>[1.000, 1.000] | **1.000<br>[1.000, 1.000]<sup>†</sup>** | **0.400<br>[0.250, 1.000]<sup>\*</sup>** | **0.857<br>[0.667, 1.000]<sup>\*</sup>** |
| **Reoperation** | Initial surgery (N=108, n=10,387) | 0.655<br>[0.547, 0.757] | **0.597<br>[0.489, 0.726]<sup>†</sup>** | 0.704<br>[0.565, 0.769] | 0.395<br>[0.302, 0.930] | 0.908<br>[0.323, 0.969] | **0.739<br>[0.477, 0.895]<sup>\*</sup>** | 0.694<br>[0.663, 0.889] | **0.515<br>[0.426, 0.688]<sup>\*</sup>** |
|  | Reoperation (N=13, n=1,455) | 0.833<br>[0.567, 1.000] | **0.956<br>[0.883, 1.000]<sup>†</sup>** | 0.769<br>[0.538, 1.000] | 0.700<br>[0.400, 1.000] | 1.000<br>[0.667, 1.000] | **1.000<br>[0.900, 1.000]<sup>\*</sup>** | 0.500<br>[0.333, 1.000] | **0.824<br>[0.571, 1.000]<sup>\*</sup>** |
| **MTS** | No MTS (N=106, n=10,506) | 0.678<br>[0.564, 0.784] | 0.664<br>[0.557, 0.784] | 0.717<br>[0.632, 0.792] | **0.478<br>[0.348, 0.826]<sup>\*</sup>** | 0.900<br>[0.550, 0.967] | 0.786<br>[0.562, 0.917] | 0.692<br>[0.646, 0.833] | **0.595<br>[0.478, 0.740]<sup>\*</sup>** |
|  | MTS (N=15, n=1,336) | 0.839<br>[0.571, 1.000] | 0.832<br>[0.622, 1.000] | 0.867<br>[0.667, 1.000] | **0.857<br>[0.571, 1.000]<sup>\*</sup>** | 0.875<br>[0.500, 1.000] | 0.857<br>[0.636, 1.000] | 0.875<br>[0.700, 1.000] | **0.857<br>[0.667, 1.000]<sup>\*</sup>** |
| **MCD** | No MCD (N=68, n=6,867) | 0.637<br>[0.509, 0.768] | 0.625<br>[0.513, 0.777] | **0.647<br>[0.588, 0.779]<sup>\*</sup>** | 0.625<br>[0.312, 0.969] | 0.667<br>[0.278, 0.972] | 0.625<br>[0.536, 0.923] | 0.667<br>[0.589, 0.933] | 0.625<br>[0.435, 0.754] |
|  | MCD (N=53, n=4,975) | 0.772<br>[0.632, 0.900] | 0.772<br>[0.641, 0.897] | **0.792<br>[0.679, 0.887]<sup>\*</sup>** | 0.571<br>[0.429, 0.952] | 0.938<br>[0.562, 1.000] | 0.857<br>[0.562, 1.000] | 0.769<br>[0.707, 0.952] | 0.686<br>[0.545, 0.842] |

**Table 3.**
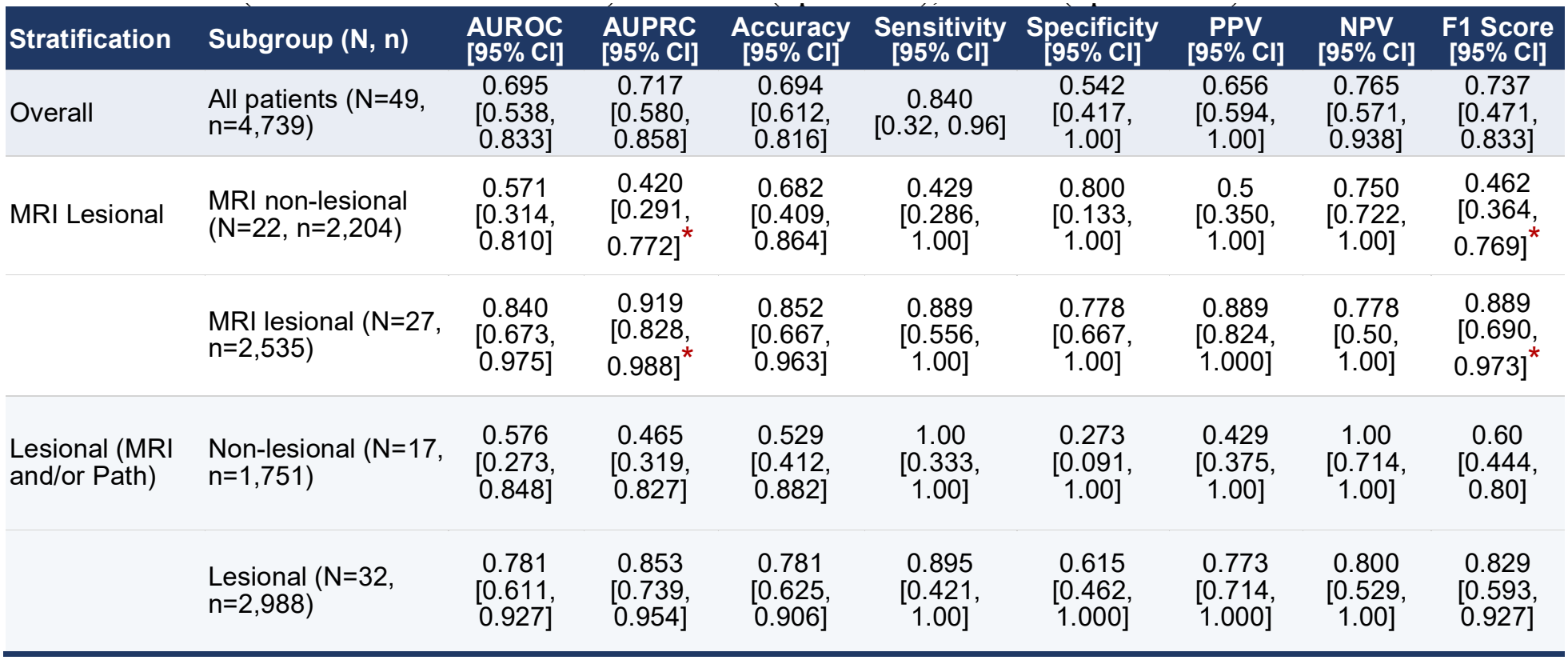
Geographic external validation performance of the 3-branch CNN model across lesional subgroups in the US testing cohort (N = 49 Patients) Abbreviations & Methods: AUROC = area under the receiver operating characteristic curve; AUPRC = area under the precision-recall curve (average precision); CI = confidence interval; CNN = convolutional neural network; NPV = negative predictive value; PPV = positive predictive value; Values represent point estimates and 95% stratified bootstrap CIs (B = 2,000 resamples) from geographic external validation of the 10-seed ensemble 3-branch CNN model (trained on ZJU [N = 72] and tested on the US cohort [UCLA and TJU, N = 49 patients, n = 4,739 SEEG contacts]). Contingency metrics were evaluated at the Youden-J locked development threshold (0.435). Between-group comparisons used the unpaired DeLong z-test for AUROC (none reached p < 0.05) and two-tailed two-sample stratified bootstrap tests for standardized prevalence-adjusted AUPRC gain [(AUPRC − π)/(1 − π)], where π is subgroup baseline prevalence and contingency metrics. Statistical Significance: * p < 0.025 (two-tailed stratified bootstrap test). Significant pairwise differences: (1) MRI Lesional Status (non-lesional vs. lesional): AUPRC (*p = 0.01), and F1 (*p = 0.003).

### Model Performance Across Demographic, Clinical, and Etiological Subgroups

In 5-fold CV of the 3-branch CNN model (N = 121 patients, n = 11,842 SEEG contacts), overall classification of post-operative non-seizure freedom (Engel classes II–IV) achieved an AUROC of 0.688 (95% CI 0.586–0.780), AUPRC of 0.669 (95% CI 0.564–0.777), accuracy of 0.711 (95% CI 0.628–0.785), and F1 score of 0.578 (95% CI 0.476–0.721; full metrics and 95% CIs in Table 2). Across demographic, clinical, and etiological subgroups, AUROC did not differ significantly (unpaired DeLong z-test: all p ≥ 0.05; Figure 2, Table 2). However, two-tailed stratified bootstrap tests of standardized prevalence-adjusted AUPRC gain and Youden-J contingency metrics demonstrated significant differences between lesional and non-lesional cohorts. In 5-fold CV, MRI-lesional patients outscored MRI non-lesional patients (N = 70 vs. 51) in AUPRC (0.792 vs. 0.540, p = 0.0320) and F1 (0.725 vs. 0.485, p = 0.0295), while MRI-visible or pathology-confirmed lesions patients outscored non-lesional patients (N = 90 vs. 31) in specificity (0.940 vs. 0.278, p = 0.0065) and positive predictive value (PPV; 0.864 vs. 0.500, p = 0.0415), whereas non-lesional patients had higher sensitivity (1.000 vs. 0.475, p = 0.0425) and negative predictive value (NPV; 1.000 vs. 0.691, p = 0.0080; Table 2). Similarly, in geographic external validation of the 3-branch CNN model (US cohort, N = 49 patients, n = 4,739 SEEG contacts; overall AUROC 0.695 [95% CI 0.538–0.833], AUPRC 0.716 [95% CI 0.580–0.858], accuracy 0.694 [95% CI 0.612–0.816], F1 0.737 [95% CI 0.471–0.833]), two-tailed stratified bootstrap tests confirmed higher performance in MRI-lesional vs. non-lesional patients (N = 27 vs. 22) for AUPRC (0.919 vs. 0.420, p = 0.01), and F1 (0.89 vs. 0.462, p = 0.003; Figure 3, 95% CIs in Table 3). Although models performed best in MRI-lesional patients, non-seizure-freedom prevalence was similar in MRI-lesional and non-lesional cohorts (47.1% vs. 39.2%; Table 1).

**Figure 2.**
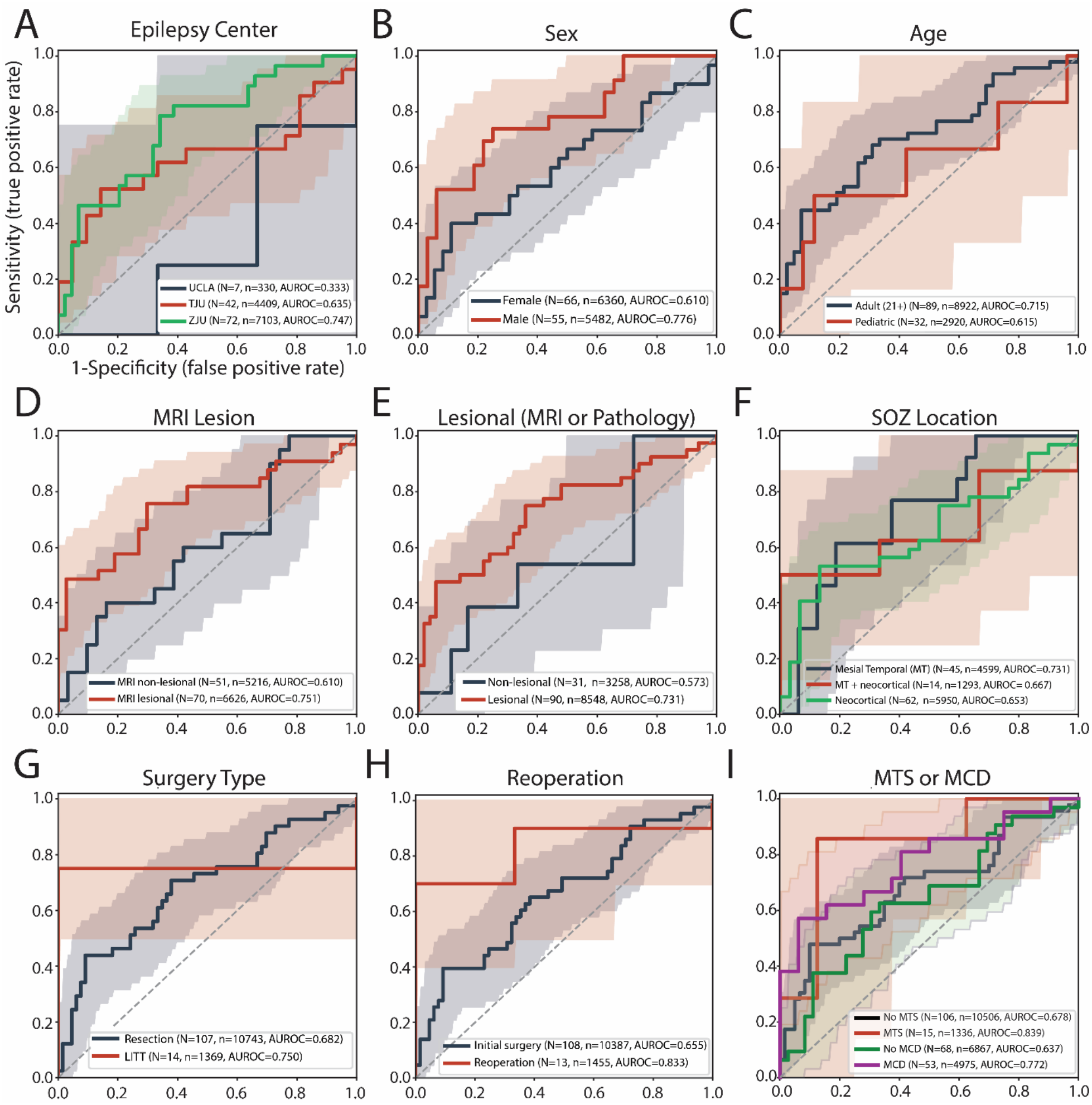
Receiver operating characteristic (ROC) curves from 5-fold cross-validation of the 3-branch CNN model across demographic, etiologic, and clinical subgroups in the 121-patient multi-center cohort. Receiver operating characteristic (ROC) curves evaluating classification performance (sensitivity vs 1-specificity) of the model 3-branch convolutional neural network (CNN) model stratified by (A) epilepsy center, (B) biological sex, (C) age group, (D) MRI lesion status, (E) combined MRI or histopathologic lesion status, (F) seizure onset zone (SOZ) localization, (G) surgery type, (H) history of prior epilepsy surgery, and (I) presence of mesial temporal sclerosis (MTS) or malformation of cortical development (MCD). Solid lines represent the ROC curves for each subgroup, shaded regions indicate 95% confidence intervals, and dashed diagonal lines represent chance performance (AUROC = 0.5). Inset legends display the number of patients (*N*), number of samples/electrodes (*n*), and area under the ROC curve (AUROC) for each cohort. None of the subgroup comparisons across panels A–I reached statistical significance (*p* < 0.05) via unpaired DeLong test.

**Figure 3.**
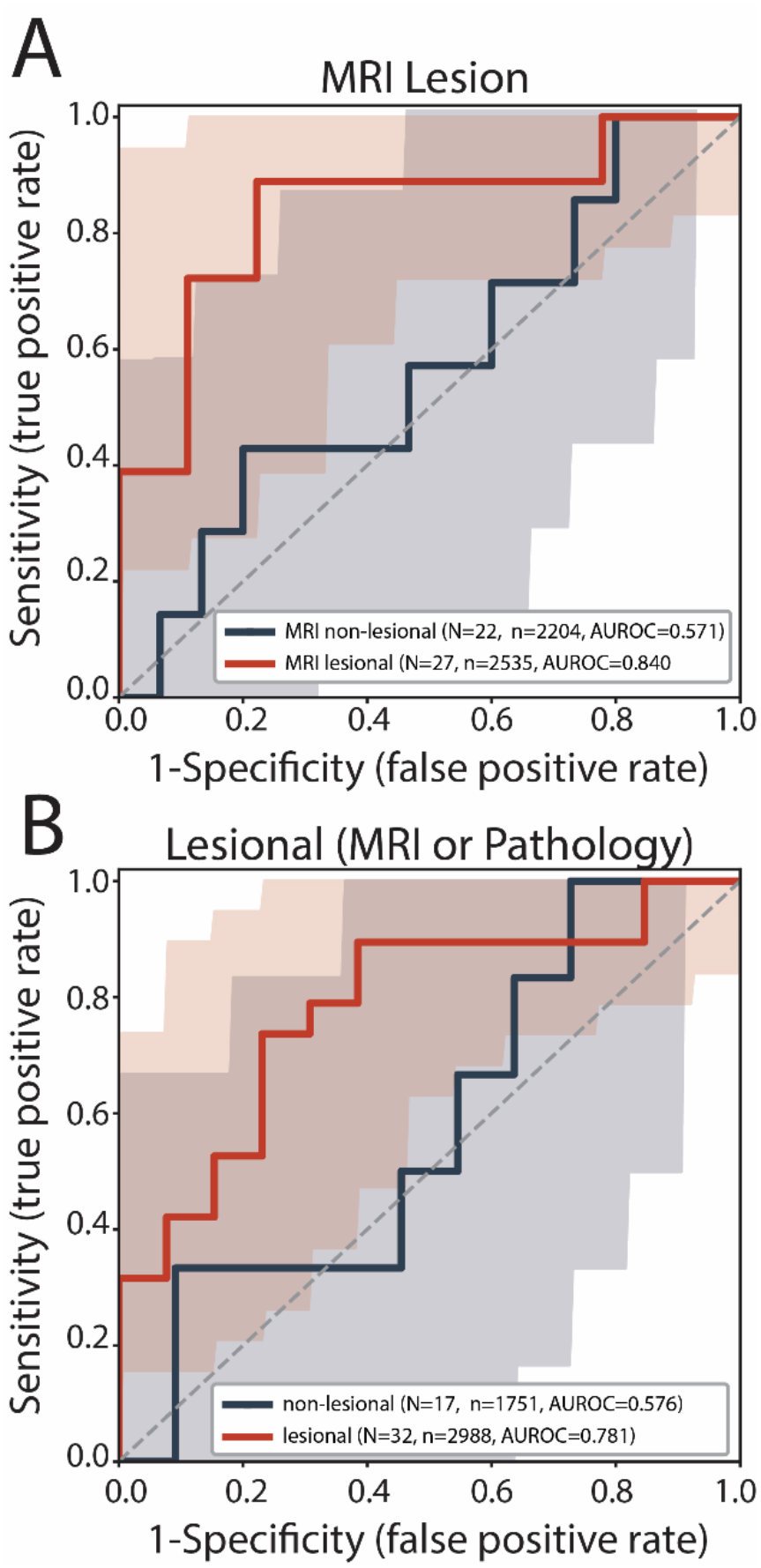
Receiver operating characteristic (ROC) curves from geographic external cross-validation of the 3-branch CNN model across clinical and demographic subgroups in the 49-patient US testing cohort. ROC curves evaluating classification performance (sensitivity vs 1-specificity) of the model 3-branch convolutional neural network (CNN) model derived from geographic external cross-validation (trained on the Chinese cohort and tested on the 49-patient US cohort), stratified by (A) MRI lesion status, and (B) combined MRI or histopathologic lesion status. Solid lines represent the ROC curves for each subgroup, shaded regions indicate 95% confidence intervals, and dashed diagonal lines represent chance performance (AUROC = 0.5). Inset legends display the number of patients (*N*), number of samples/electrodes (*n*), and area under the ROC curve (AUROC) for each cohort. None of the subgroup comparisons across panels A–C reached statistical significance (*p* < 0.05) via unpaired DeLong test.

In 5-fold CV of the CNN (Figure 2, Table 2), two-tailed stratified bootstrap tests also revealed significantly higher performance in patients with vs. without malformations of cortical development (MCD, N = 53 vs. 68; accuracy 0.792 vs. 0.647, p = 0.0480), with vs. without mesial temporal sclerosis (MTS, N = 15 vs. 106; sensitivity 0.857 vs. 0.478, p = 0.0340; F1 0.857 vs. 0.595, p = 0.0230), and in reoperations vs. initial surgery (N = 13 vs. 108; AUPRC 0.956 vs. 0.597, p = 0.0065; PPV 1.000 vs. 0.739, p = 0.0135; F1 0.824 vs. 0.515, p = 0.0155).

Patients undergoing LITT vs. open resection (N = 14 vs. 107) had higher AUPRC (0.961 vs. 0.602, p = 0.0410), PPV (1.000 vs. 0.750, p = 0.0095), and F1 (0.857 vs. 0.554, p = 0.0120), whereas open resection had higher NPV (0.723 vs. 0.400, p = 0.0415). NPV was higher in pediatric (<21 years) vs. adult (≥21 years) patients (N = 32 vs. 89; 0.885 vs. 0.600, p = 0.0035) and NPV was higher in mesial temporal (MT) vs. neocortical seizure onset zones (SOZ, N = 45 vs. 62; 0.839 vs. 0.634, 3-way Bonferroni-adjusted p = 0.0315), while PPV was higher in MT + neocortical vs. MT SOZ (N = 14 vs. 45; 1.000 vs. 0.571, Bonferroni-adjusted p = 0.0285). No significant pairwise differences were observed across biological sex in either validation (all p ≥ 0.077) or across study centers in 5-fold CV (all p ≥ 0.05; Tables 2 and 3). The 5-fold CV subgroup contingency metrics reflect exploratory within-subgroup post-hoc Youden’s J thresholds, whereas external US metrics use the single locked ZJU developmental threshold.

### Spatial and Temporal Influences on Model Performance

To assess whether temporal or spatial under sampling influenced the accuracy of the CNN for the overall classification of post-operative non-seizure freedom, we quantified temporal sampling in each individual subject as both the duration of iEEG used to identify HFO/IES and the number of distinct evenings of consecutive nights of sleep data used. Spatial sampling was quantified as the number of SEEG contacts exhibiting one or more HFO/IES events during the recording per patient. Generalized linear models (GLMs) showed no association between recording duration and number of nights sampled, and the probability of correct outcome classification (interaction GLM χ² = 3.60, p = 0.309, duration × nights p = 0.211; main-effects GLM χ² = 1.86, p = 0.395, “duration” p = 0.870, nights p = 0.186; (eMethods 7, Figure e2A,B). Spatial logistic regression demonstrated no relationship between total implanted electrode contacts with at least one HFO/IES and classification accuracy (β = 0.00576, SE = 0.00713, t = 0.807, p = 0.420, χ² = 0.657, Figure e2C,D). Implanted electrode contact count did not differ between incorrect (n = 35; median = 93, IQR = 46) and correct (n = 86; median = 100, IQR = 37) post-operative seizure outcome predictions (Wilcoxon rank-sum z = 0.920, p = 0.357, Figure e2C,D).

### SHAP Feature Attribution and Neurophysiological Biomarker Analysis

To interpret the 3-branch CNN’s decision-making mechanism across the 121-patient cohort in 5-fold CV, we quantified feature attributions using SHapley Additive exPlanations (SHAP; eMethods 6). Surgical resection status and stereotactic coordinates (*x*, *y*, *z*) accounted for 68.8% of global predictive importance, with the remaining 31.2% distributed across the 39 neurophysiological HFO and spike features (eResults 2). Stratified by malformation of cortical development (MCD) status (*n* = 53 MCD vs. *n* = 68 non-MCD), three biomarkers exhibited both false discovery rate (FDR)–surviving differences in signed SHAP attributions (*q* = 0.0382) and significantly elevated physical values in MCD patients (Figure 4A): (1) the rate of ripples coupled to the delta oscillation DOWN state (SHAP median −0.0102 vs. 0.0009, *p* = 0.0011; physical mean 3.18 [95% CI 2.70–3.66] vs. 2.51 [95% CI 2.23–2.80], Welch *p* = 0.0180); (2) ripple-on-background EEG oscillation (RonO) peak spectral power extreme value (*z* = 3; SHAP median −0.0128 vs. 0.0101, *p* = 0.0020; physical mean 6.29 [95% CI 6.22–6.36] vs. 6.17 [95% CI 6.12–6.22], Welch *p* = 0.0075); and (3) RonO power peak mean value (SHAP median −0.0197 vs. 0.0038, *p* = 0.0029; physical mean 5.78 [95% CI 5.75–5.81] vs. 5.73 [95% CI 5.72–5.75], Welch *p* = 0.0215)(Figure 4B). Similarly, comparing MRI-lesional (*n* = 70) with MRI non-lesional (*n* = 51) patients, RonO peak spectral power extreme value (*z* = 3) was the sole biomarker to survive FDR correction, exhibiting more negative signed SHAP attributions (*q* = 0.0154) paired with higher physical values (Welch *p* = 0.0078; eResults 2). Together, these findings indicate that epileptogenic networks in MCD and MRI-lesional patients generate higher-power RonO and, in the case of MCD, delta-DOWN–coupled ripples, and resecting contacts enriched with these biomarkers drives the CNN to predict postoperative seizure freedom.

**Figure 4.**
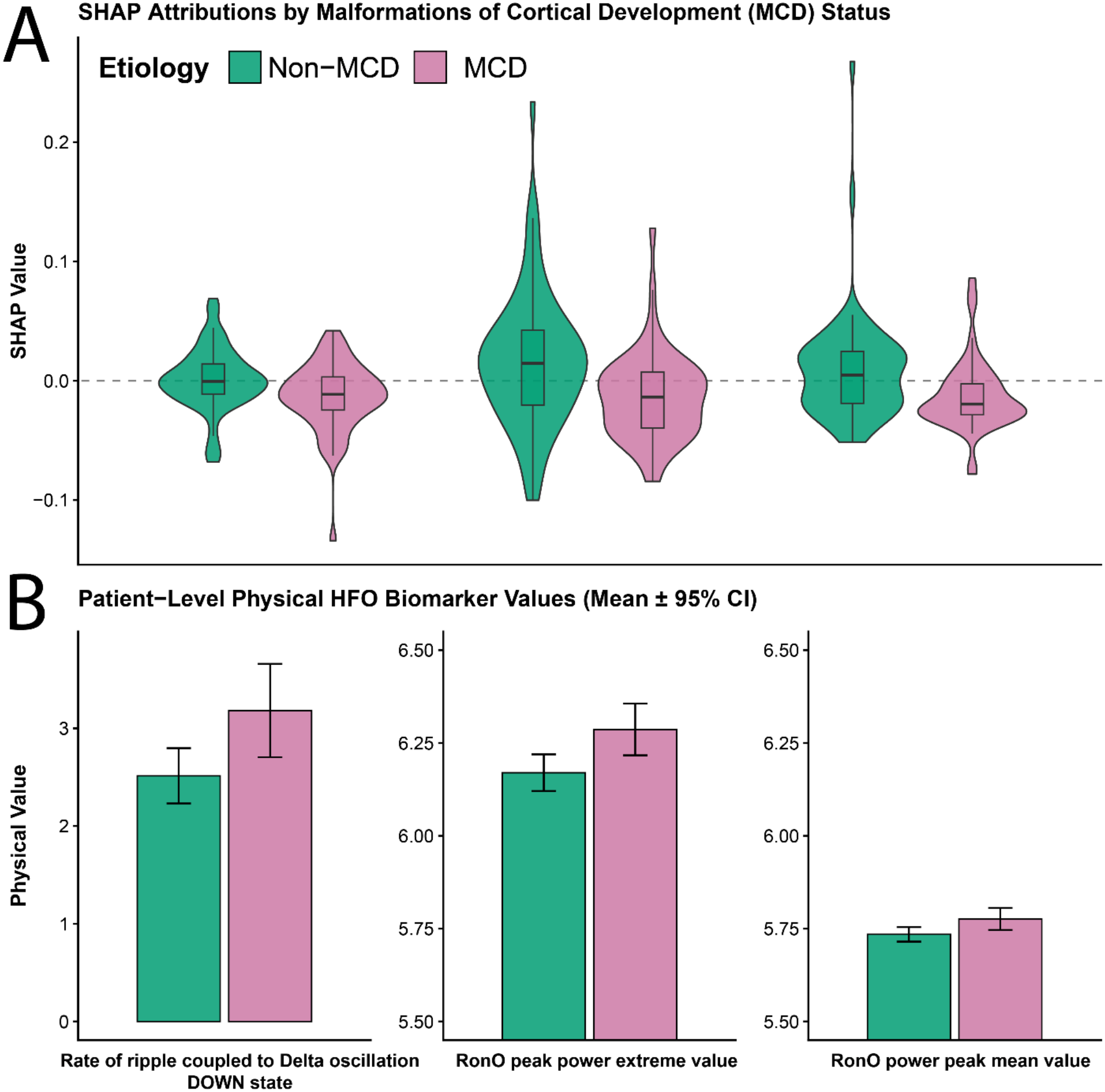
Coupled SHAP attributions and physical HFO biomarker values stratified by malformation of cortical development (MCD) status. (A) Violin and embedded box plots (median, IQR) of patient-level signed SHAP attributions and (B) bar plots (mean ± 95% CI across active contacts) of corresponding physical HFO biomarker values comparing Non-MCD (n = 68, green) and MCD (n = 53, magenta) cohorts. In Panel A, the dashed horizontal line indicates SHAP = 0.0; positive values (> 0) shift 3-branch CNN predictions toward post-operative seizure recurrence (1, Engel II–IV), whereas negative values (< 0) shift predictions toward seizure freedom (0, Engel I). Out of all 39 evaluated neurophysiological HFO biomarkers, the three features shown were the only ones to exhibit both statistically significant differences in SHAP attributions (surviving Benjamini–Hochberg false discovery rate [FDR] multiple-comparisons correction at q = 0.0382 in rank-based marginal linear regression adjusted for seizure outcome and classification accuracy) and statistically significant differences in underlying physical HFO values between the MCD and Non-MCD cohorts. Specifically, across all three surviving biomarkers, MCD patients exhibited significantly more negative SHAP attributions paired with significantly higher physical HFO values than Non-MCD patients: (1) rate of ripples coupled to the delta oscillation DOWN state: SHAP median −0.0102 vs. 0.0009 (−20.35 ranks, p = 0.0011, q = 0.0382) and physical mean 3.18 (95% CI 2.70–3.66) vs. 2.51 (95% CI 2.23–2.80; Welch p = 0.0180, Mann–Whitney U p = 0.0492); (2) ripple-on-oscillation (RonO) peak power extreme value: SHAP median −0.0128 vs. 0.0101 (−19.41 ranks, p = 0.0020, q = 0.0382) and physical mean 6.29 (95% CI 6.22–6.36) vs. 6.17 (95% CI 6.12–6.22; Welch p = 0.0075, Mann–Whitney U p = 0.0122); and (3) RonO power peak mean value: SHAP median −0.0197 vs. 0.0038 (−18.99 ranks, p = 0.0029, q = 0.0382) and physical mean 5.78 (95% CI 5.75–5.81) vs. 5.73 (95% CI 5.72–5.75; Welch p = 0.0215, Mann–Whitney U p = 0.0398). Considered together, Panels A and B demonstrate that MCD epileptogenic networks physically generate higher rates of delta-DOWN–coupled ripples and greater RonO spectral power (Panel B), and when these elevated HFO-generating contacts are resected, the CNN assigns them negative SHAP attributions (Panel A) that drive predicted probabilities toward post-operative seizure freedom.

## Discussion

We asked whether deep learning utilizing stereotactic coordinates of SEEG contacts, resection labels, and a diverse set of inter-ictal HFO/IES features characterized in iEEG recordings during inter-ictal non-REM sleep could be adequately trained and tested to accurately label post-operative non-seizure-freedom for individual subjects. We further asked whether the accuracy of the model differed in demographic, etiologic, clinical subgroups. To model these features, we implemented a late-fusion, 3-branch CNN architecture and utilized both an exploratory 5-fold CV approach and a more rigorous geographic external validation approach.

This 3-branch CNN successfully predicted post-operative seizure outcomes and generalized across an independent geographic external validation cohort. Across both internal 5-fold cross-validation and geographic external validation, model performance was consistently and significantly higher in patients with MRI- or histopathologically confirmed lesions than in non-lesional patients. Historically, epilepsy surgery has targeted structural lesions^33^, and postoperative seizure outcomes remain superior in lesional versus non-lesional mesial temporal lobe and focal neocortical epilepsies^34–36^. During Phase 2 EMU evaluation with SEEG, non-lesional cases more frequently exhibit diffuse networks and bilateral onsets^37^, as well as electroclinical discordance^38^. Our results indicate that deep learning analysis of interictal HFO and IES features could support more effective surgical planning when an MRI lesion anchors SEEG implantation but offers limited utility in non-lesional patients possibly due to SEEG spatial undersampling, diffuse epileptogenic networks, or both.

Prior investigations have linked postoperative seizure freedom to the complete resection of discrete HFOs, particularly fast ripples^6,7,25,39^. Other studies have used resection ratios of fast ripple^5,9,10^ to discriminate patients rendered seizure free. In one such study, the fast ripple resection ratio was held fixed and tested on an external validation set. Patients with a fast ripple resection ratio of ≥0.6 were significantly more likely to achieve a favorable postsurgical outcome (diagnostic OR: 10; 95% CI: 2.7–396). These results align with our findings, and like our study, this investigation included patients who underwent LITT^9^. Other recent studies utilized ML approaches like ours and combined multiple HFO/IES features. One such study used an XGBoost algorithm and could predict outcome in the 142-patient derivation cohort with an AUROC curve of 0.73 but not the 56-patient geographic external validation cohort^40^. Another such study used a random forest algorithm and leave-one-out-CV in 62 children and could label seizure freedom with a AUROC of 0.89^41^. In our prior study of 78 patients^27^, 5-fold CV achieved an AUROC curve of 0.90. The lower AUROC values in the present study (0.688 in five-fold CV and 0.695 in external validation), compared with 0.90 in our previous study of 78 patients, may reflect differences in cohort heterogeneity, model development, and validation procedures, and may provide more conservative estimates of predictive performance. Taken together, our deep learning results combining a plurality of HFO/IES features to accurately label seizure outcome are in accord with the past studies investigating complete resection of HFO, resection ratios of single HFO features, and more recent efforts combining multiple HFO features with ML approaches.

By training a CNN on multiple HFO/IES features to classify postoperative seizure outcomes across diverse demographic, etiologic, and clinical subgroups, we were able to investigate electrographic phenotyping in epilepsy^42^ using a SHAP-based approach. In patients with MCD, we found that higher rates of ripples coupled to delta oscillations within resected tissue were strongly associated with postoperative seizure freedom. This aligns with prior studies describing an increased rate of gamma/ripple-on-delta brush activity in electrode contacts colocalized with focal cortical dysplasia^43^. SHAP analysis further demonstrated that in both patients with MCD and those with MRI-lesional epilepsy, higher-power ripples within the resection cavity were associated with seizure freedom—consistent with prior reports showing that high-power ripples accurately localize the SOZ^44^. We did not rank individual HFO/IES features via SHAP, though our prior work found rates of HFO-IES and pre-IES HFOs most important^27^.

This study had several limitations. Pre-assembly institutional and central exclusion counts were not systematically recorded across sites during two-stage eligibility screening, preventing a quantitative comparison between included and excluded surgical candidates. Furthermore, MRI and PET scanners, neuroradiologic interpretation, and histopathologic protocols and assessment likely varied across the three centers. Because the final cohort was restricted to 121 patients with complete multimodal data, prospective studies with consecutive enrollment and standardized attrition tracking are needed to rule out complete-case selection bias. Furthermore, despite dropout regularization, integrating 39 HFO/IES features with stereotactic coordinates and resection labels in Branch 1 and summary statistics in Branch 2 risks overfitting, potentially memorizing center-specific implantation trajectories and surgical cavities. Lastly, although analytical class-weight correction achieved near-ideal internal calibration-in-the-large (O/E = 0.98), the internal calibration slope remained below unity (0.47), and the external calibration slope (0.82, 95% CI 0.09–1.56) was not improved by development-set recalibration, indicating probability estimates that warrant caution when interpreting raw risk scores alone^20,28–31^.

With respect to usability and clinical translation of these neurophysiological software and deep learning tools, the current process is semi-automated and requires expertise to prevent detection of artifactual iEEG signals, SEEG contact labeling (i.e., naming), and valid processing of the neuroimaging data including manual labeling of the SEEG contacts in the resection/ablation cavity. Given the sub-unity calibration slopes and baseline outcome rate differences across cohorts, external validation in larger multicenter cohorts with local intercept updating and slope recalibration when sufficient validation samples are available is required before clinical deployment, particularly in non-lesional and smaller clinical subgroups. Improved calibration and human-in-the-loop usability could also be achieved using a Bayesian CNN. Nevertheless, our findings support a future prospective trial in presurgical MRI-lesional epilepsy^12^ comparing postoperative outcomes from standard-of-care resection or ablation margins against margins virtually refined by our deep learning model via an ethical, human-in-the-loop clinical workflow^45^. Integrating a similar model with clinical nomograms^46^ could also steer patients unlikely to benefit from resection or ablation toward neuromodulation^13,14^.

## Acknowledgment

The authors would like to thank Ms. Sarah Johnson at Thomas Jefferson for her assistance in data curation.

## AI Disclosure Statement

AI/LLM tools were used for writing/editing and code assistance.

## Principal Author Full Data Access Statement

The principal author (S.A.W.) had full access to all study data and takes responsibility for the integrity of the data and the accuracy of the data analysis.

## Study Funding

This work was fully supported by the National Institute of Health K23 NS094633, a Junior Investigator Award from the American Epilepsy Society (S.A.W.), a AI3 Diffusion Award from Stony Brook University (S.A.W), R01 NS106957 (R.J.S.) and R01 NS033310 and Christina Louise George Trust (J.E.), and National Natural Science Foundation of China, 82471469 (S.W.) The views, opinions and/or findings contained in this material are those of the authors and should not be interpreted as representing the official views or policies of the U.S. or Chinese Government or the American Epilepsy Society.

## Disclosure

S.G., M.D., Y.C., G.C., L.K., C.M., S.W. R.S., J.E., I.F. C.W., P.D., J.H., Y.Q. V.R., M.A., and S.A.W have no disclosures, M.R.S has received compensation for speaking at continuing medical education (CME) programs from Medscape, Projects for Knowledge, International Medical Press, and Eisai. He has consulted for Medtronic, Neurelis, and Johnson & Johnson. He has received research support from Eisai, Medtronic, Neurelis, SK Life Science, Takeda, Xenon, Cerevel, UCB Pharma, Janssen, and Engage Pharmaceuticals. He has received royalties from Oxford University Press and Cambridge University Press.

## Notes

### Author Declarations

All patients gave verbal and written informed consent prior to participating in this research, which was approved by the institutional review boards of the University of California Los Angeles, USA (IRB # 10-001452), Thomas Jefferson University, USA (IRB # 21E.122), and Zhejiang University, Peoples Republic of China (IRB # IR2022189). Eligible patients were identified through queries of pre-existing clinical databases. The sharing and secondary analysis of this de-identified data at Stony Brook University, USA was deemed IRB exempt (IRB # 2024-00345).

