## Supplementary Material for "Deep Learning of SEEG High-Frequency Oscillations Predicts Postsurgical Seizure Outcomes Best in Lesional Epilepsy"

**Short Title:** Deep Learning of SEEG HFOs in Lesional Epilepsy *(47 characters)*

**Authors:** Shreya Gupta, MS^1^, Matthew Dicicco, BS^1^, Yihe Chen, MD^1,4^, Gargi Chakraborti MS^1^, Liam Knowles BA^1^, Charles Mikell III, MD^2^, Shuang Wang, MD PhD^4^, Richard J. Staba PhD^9^, Jerome Engel Jr, MD, PhD.^9-12^, Itzhak Fried, MD, PhD^10^, Chengyuan Wu, MD, MSe^6^, Petar Djuric, PhD^3^, Jennifer Hopp, MD^8^, Yusuf Qwareeq, PhD^6,7^, Valid Rastegar, MS^6^, Mahdi Alizadeh, PhD^6^, Michael R. Sperling, MD^5^, Shennan Aibel Weiss, MD, PhD^1^*

^1^Department of Neurology, Stony Brook University, Stony Brook, USA ^2^Department of Neurosurgery, Stony Brook University, Stony Brook, USA ^3^Department of Electrical and Computer Engineering, Stony Brook University, Stony Brook, USA ^4^Department of Neurology, Epilepsy Center, Second Affiliated Hospital of Medical College, Zhejiang University, Zhejiang, China ^5^Department of Neurology, Thomas Jefferson University, Philadelphia, PA, USA ^6^Department of Neurosurgery and Neuroradiology, Thomas Jefferson University, Philadelphia, PA, USA, ^7^Department of Electrical and Computer Engineering, Temple University, Philadelphia, PA, United States of America, ^8^Department of Neurology, University of Maryland, Baltimore, MD, USA, ^9^Department of Neurology, David Geffen School of Medicine at UCLA, Los Angeles, CA, USA ^10^Department of Neurosurgery, David Geffen School of Medicine at UCLA, Los Angeles, CA, USA ^11^Department of Neurobiology, David Geffen School of Medicine at UCLA, Los Angeles, CA, USA ^12^Department of Psychiatry and Biobehavioral Sciences, David Geffen School of Medicine at UCLA, Los Angeles, CA, USA

* Corresponding Author:

Shennan Aibel Weiss MD, PhD

101 Nicolls Rd

HSC12-091

Stony Brook, NY 11794

Shennan.Weiss@stonybrookmedicine.edu

**Supplemental Data: eMethods**

**eMethods 1. Semi-Automated HFO Detection, Categorization, and Quantification Pipeline (HFO Engine/EZ-Detect)**

Interictal high-frequency oscillations (HFOs) and inter-ictal epileptiform spikes/discharges (IES/IED) were detected, categorized, and quantified from 10-minute artifact-free NREM sleep intracranial EEG (iEEG) recordings from depth electrodes (sampled at 2,000 Hz) using a validated, open-source automated digital signal processing suite (EZ-Detect / HFO-Engine; https://github.com/shenweiss) implemented in MATLAB (MathWorks, Natick, MA, USA) and Python^1–5^. All signal processing and event detection steps were executed blinded to clinical metadata, surgical resection margins, and post-operative seizure outcomes.

In Stage 1 of the detection algorithm, a custom Hilbert detector, using independent component analysis for artifact reduction and exclusion, was used to process continuous iEEG recordings from each contact to identify putative ripple and fast ripple events. In Stage 2 the putative HFO events were transformed into the time-frequency domain using complex Morlet wavelet convolution across ripple (80–200 Hz) and fast ripple (200–600 Hz) frequency bands. Topographical analysis of time-frequency power isocontours was subsequently applied to distinguish true neurophysiological oscillations from sharp-IES (Gibb's phenomenon). Putative HFO candidates exhibiting closed-loop power isocontour groups with a duration of at least four complete oscillatory cycles were classified as true oscillatory events, whereas open-loop contours spanning broad frequency ranges were identified as sharp-epileptiform-spikes^1^. The topographical analysis categorized all HFO as: 1) ripples on oscillatory background activity (RonO); 2) ripples superimposed on epileptiform spikes (RonS); 3) fast ripples on oscillatory background activity (fRonO); and fast ripples superimposed on epileptiform spikes (fRonS); and also served to measure the spectral content and power of each HFO^1–5^.

To analyze the coupling between RonO and fRonO events, the intracranial EEG (iEEG) recordings were downsampled to 500 Hz. An optimized Hamming-windowed FIR band-pass filter (0.1–2 Hz) was then applied to isolate the slow wave and (2-4 Hz) for the delta wave. In each iEEG channel, epochs of slow and delta wave bursts were identified by applying thresholds to the normalized instantaneous amplitude of the Hilbert-transformed band-pass filtered signal. During each identified slow and delta wave epoch, the instantaneous phases of the slow wave in the proximal iEEG channel were measured for each occurring high-frequency oscillation RonO and fRonO using a phasor transformation^3,6^. A similar phasor approach was also used to measure phase amplitude coupling of RonS with respect to the underlying IES^7^.

Following automated detection, annotated intracranial EEG segments were visually audited in Natus™ Brain Quick™ (Venice, Italy) to exclude epochs contaminated by muscle artifact, movement arousals, or transitions out of slow-wave NREM sleep. All HFO events and their associated metadata were stored in a custom MongoDB database.

**eMethods 2. Description of the 39 Neurophysiological HFO Features and Contact-Level Derived Inputs for Deep Learning Training and Testing**

For each implanted SEEG electrode contact, the automated HFO-Engine extracted 39 neurophysiological biomarkers (i.e., features). These 39 HFO features were composed of 3 categories: a) HFO event rates; b) relative measures of HFO phase-amplitude coupling to slower oscillations, measures of HFO coupling to IES phase, and temporal comparisons of HFO and IES utilizing bootstrapping; and c) HFO metrics related to HFO spectral content or HFO spectral power.

The first category of features, the HFO event rates, included the following: 1) rate of fRonO_prior_IES (<300 msec); 2) rate of RonO_prior_IES (<300 msec); 3) rate of fRonS; 4) rate of RonS; 5) rate of sharp-spikes; 6) rate of RonO_fRonO_coincidences; 7) rate of fRonO; 8) rate of RonO; 9) rate of fRonO coupled to approximated DOWN state of slow waves^3,8–10^; 10) rate of RonO coupled to approximated DOWN state of delta waves; and 11) rate of RonO coupled to approximated DOWN state of slow waves. At the single contact level, the absence of these 11 biomarkers was recorded at a rate of zero.

The second category of features were relative measures of HFO phase-amplitude coupling to slower oscillations, measures of HFO coupling to epileptiform spike phase, and temporal comparisons of HFO and IES utilizing bootstrapping and included the following: 12) The ratio of fRonO events occurring during the approximate UP-DOWN transition of the slow wave as compared to the DOWN-UP transition of the slow wave; 13) The strength of coupling of ripple to the phase of the IES during RonS events using the Rayleigh Z-test^7^; and 14,15) The bootstrapping measures (fRonO_spike_bootstrap and RonO_spike_bootstrap) that quantify statistical enrichment expressed as a standardized z-score of fast ripples (fRonO) or ripples (RonO) on oscillations occurring within (<300 msec} prior to an IES relative to chance. For each electrode contact, the observed count of pre-IES HFOs was determined by calculating the minimum positive latency between each fRonO or RonO onset and the subsequent IES timestamp. A contact-specific null distribution was then constructed across 500 bootstrapped surrogate iterations in which the total event counts and true IES timestamps were held constant while the fRonO or RonO onset times were uniformly randomized across the artifact-free recording duration. Finally, the z-score was computed by subtracting the mean surrogate count of pre-IES events (<300 msec) from the observed count and dividing by the standard deviation of the 500 surrogate iterations^11^. The absence of these four HFO features was labeled as zero at the single contact level and not as missing data (i.e., NaN not a number).

Encoding absent HFO subtype features numerically (as 0) rather than as NaN preserves the true spatial sparsity of the intracranial implant by explicitly weighting patient-level summaries by the proportion of silent electrode contacts. Conversely, treating silent contacts as NaN and imputing them with active-contact means would artificially project focal epileptogenic activity from a few active contacts across the entire electrode array, erasing the spatial boundary between epileptogenic and non-epileptogenic tissue.

The third category of 24 features measured the spectral peak frequency and power of the HFOs. distributions (24 features): for each of the four HFO subtypes (RonO, RonS, fRonO, fRonS), the mean, standard deviation (stdev), and extreme value at a standardized threshold of z = 3 for both peak spectral frequency (freq_pk) and peak spectral power (power_pk); The absence of these four biomarkers, equating to a total of 24 HFO features, was also labeled as zero at the single contact level and not as missing data (i.e., NaN not a number) according to the rationale above.

**eMethods 3. Deep-Learning Architectures and Methodology for Postoperative Seizure Outcome Prediction, and Justification of Model Architecture**

**Shared Model Architecture**

The two selected models share a common three-branch convolutional neural network (CNN) framework designed to integrate contact-level neurophysiological measurements, derived patient-level features, and surgical resection information. Although the models differ in their patient-level feature representations and convolutional configurations, the fundamental organization and function of each branch remain consistent.

The first branch (B1) processes 43 input features per electrode contact, comprising three MNI stereotactic coordinates (x, y, z), 39 neurophysiological HFO/IES features (described in eMethods 2), and a binary indicator specifying whether the contact was located within the surgical resection. These inputs are processed through two one-dimensional convolutional (Conv1D) layers, each followed by a rectified linear unit (ReLU) activation and spatial dropout. The convolutional layers learn local relationships between contact-level features, while a subsequent attention mechanism assigns weights to individual contact representations. These weights are used to construct a fixed-length representation of the learned contact-level features for each patient.

The second branch (B2) focuses on the global characterization of each patient's neurophysiological profile and its relationship to surgical resection. Patient-level predictors are generated by aggregating contact-level measurements across all contacts and those within the surgical resection. The resulting feature vector is subsequently processed through a fully connected dense layer to learn a patient-level representation. The specific methods of feature construction differ between the two models and are described in the following subsection.

The third branch (B3) processes three measures of surgical resection extent: the total number of contacts, the number of resected contacts, and the proportion of contacts resected. These measures provide explicit information regarding the extent of resection relative to the patient's sampled electrode contacts.

The learned representations from all three branches are concatenated and passed through a dropout-regularized fully connected layer, followed by a single output unit with sigmoid activation. The resulting continuous probability represents the predicted likelihood of postoperative non-seizure freedom (Engel classes II–IV, coded as 1), with postoperative seizure freedom corresponding to Engel class I (coded as 0).

### Model-Specific Architectural Differences

Within this shared framework, the architectures selected for nested five-fold cross-validation and external validation differ in four principal respects: the construction of patient-level predictors in B2, the introduction of inter-electrode padding in B1, the configuration of the convolutional kernel sizes in B1, and the range of tunable regularization parameters. These modifications were investigated to assess whether alternative patient-level feature representations, improved characterization of local contact relationships, and greater flexibility in model regularization could enhance predictive performance.

#### Architecture for Nested Five-Fold Cross-Validation

In the architecture selected for nested five-fold cross-validation, contact-level measurements were aggregated to capture both the overall distribution of each feature across the sampled contacts and its characteristics within the surgical resection. Specifically, three summary statistics were calculated for each of the 42 contact-level features: the mean across all contacts, the standard deviation across all contacts, and the mean across resected contacts. The resulting 126 summary statistics were combined with the three measures of resection extent described in B3, yielding a total of 129 patient-level predictors for B2.

Within B1, both convolutional layers utilized a fixed kernel size of three. Electrode contacts were arranged sequentially without explicit separation between successive depth electrodes. Consequently, contacts belonging to different electrodes could be treated as neighboring contacts during convolution, despite not necessarily being anatomically adjacent.

Model regularization was implemented through spatial dropout following the convolutional layers, dropout within the dense projections and attention mechanism of B1, and dropout within the final dense layer following concatenation of the three branch outputs. Dropout rates were optimized within predefined ranges during hyperparameter selection.

#### Architecture for External Validation

The architecture selected for external validation introduced an alternative approach to patient-level feature construction that more explicitly incorporates the relationship between neurophysiological measurements and surgical resection. For each of the 39 neurophysiological features, a feature-specific resection ratio was calculated by dividing the sum of its values across resected contacts by the corresponding sum across all contacts. This yielded 39 patient-level predictors for B2 that, in contrast to the summary statistics employed in the five-fold cross-validation model, emphasize the relative removal of neurophysiological feature burden rather than its absolute magnitude or variability across contacts. The three measures of resection extent were retained independently in B3.

A major modification to B1 involved the introduction of inter-electrode padding. Two zero-valued padding rows were inserted between successive depth electrodes to introduce explicit separation between contacts belonging to different electrodes within the input sequence. This modification was intended to reduce artificial adjacency between separate electrodes and encourage the convolutional layers to learn meaningful relationships among contacts belonging to the same electrode.

Additionally, rather than imposing a fixed convolutional kernel size, the kernel sizes of the two convolutional layers were treated as independently tunable hyperparameters, each ranging from one to five. This modification provided greater flexibility in determining the extent of local contact relationships incorporated into the learned representations.

Although the same regularization mechanisms were retained, the permissible dropout ranges within the dense projections and attention mechanism of B1, as well as the final dense layer, were expanded. This modification allowed greater flexibility in determining the degree of regularization during hyperparameter optimization. The search range for spatial dropout following the convolutional layers remained unchanged.

The principal architectural similarities and differences between the two models are summarized in the table below. Detailed procedures for contact ordering, padding, masking, preprocessing, hyperparameter optimization, and regularization are described in subsequent subsections.

#### Comparison of Model Architectures

| **Architectural component** | **Five-fold cross-validation model** | **External validation model** |
| --- | --- | --- |
| B1: Input features per contact | 43 | 43 |
| B1: Convolutional layers | 2 | 2 |
| B1: Convolutional kernel sizes | Fixed at 3 | Independently optimized (1–5) |
| B1: Inter-electrode padding | None | Two masked zero-valued rows between successive electrodes |
| B1: Contact aggregation | Attention mechanism | Attention mechanism |
| B1: Spatial dropout range | 0.1–0.3 | 0.1–0.3 |
| B1: Dense projection dropout range | 0.1–0.3 | 0.1–0.6 |
| B1: Attention dropout range | 0.1–0.3 | 0.1–0.6 |
| B2: Patient-level feature representation | Summary statistics and resection extent | Feature-specific resection ratios |
| B2: Number of input features | 129 | 39 |
| B3: Resection extent predictors | 3 | 3 |
| Final dense layer dropout range | 0.2–0.5 | 0.1–0.6 |
| Output activation | Sigmoid | Sigmoid |

### Data Preparation and Preprocessing

#### Electrode Contact Ordering

To prepare the contact-level inputs for both architectures, electrode contacts were arranged alphanumerically, with all contacts belonging to the same depth electrode grouped together. This ordering was maintained consistently across all training and evaluation runs to avoid introducing variability in model predictions arising from changes in contact sequencing. Contact ordering is particularly relevant to the convolutional operations in B1, as local relationships are learned according to the sequential arrangement of contacts.

In the five-fold cross-validation model, contacts were arranged in a continuous sequence without separation between successive depth electrodes. In the external validation model, two zero-valued rows were inserted between successive depth electrodes while preserving the same underlying contact ordering. This separation was introduced to reduce the influence of artificial adjacency between contacts belonging to different depth electrodes and encourage the convolutional layers to learn relationships among contacts within the same electrode.

#### Sequence Padding and Attention Masking

To accommodate differences in the number of electrode contacts across patients, all contact sequences were padded to a uniform length. In the five-fold cross-validation model, this length was determined by the maximum number of contacts recorded for any patient across the study cohort. Patients with fewer contacts were accommodated by appending zero-valued rows to the end of their contact sequences.

For the external validation model, the sequence length also accounted for the additional rows introduced through inter-electrode padding. Because the longest contact sequence occurred within the external evaluation cohort, a fixed sequence length of 221 rows was established before model development to ensure compatibility between the development and external evaluation datasets. This input dimension was maintained throughout model development, hyperparameter optimization, training, and external evaluation.

For both architectures, a binary mask was constructed to distinguish genuine electrode contacts from artificially introduced padding. Genuine contacts were assigned a mask value of one, whereas padded positions were assigned a value of zero. In the external validation model, this mask identified both inter-electrode and end-of-sequence padding.

Padded rows were excluded from the calculation of feature standardization parameters and retained their zero-valued representation following preprocessing. Similarly, patient-level predictors in B2 and resection extent measures in B3 were derived exclusively from genuine electrode contacts.

Within the attention mechanism of B1, attention scores corresponding to padded positions were assigned a large negative constant (−10⁹) before softmax normalization. This effectively assigned zero attention weight to padded positions, preventing them from directly contributing to the attention-weighted patient representation.

Although padded positions were excluded from attention aggregation, they remained part of the input sequence during convolution. Inter-electrode padding therefore reduced artificial adjacency between successive depth electrodes without necessarily eliminating all convolutional interactions across electrode boundaries.

#### Handling of Missing and Zero-Valued Features

In addition to distinguishing genuine contacts from padding, preprocessing distinguished missing contact-level measurements from genuine zero-valued measurements. Zero values recorded at actual electrode contacts were retained because the absence of a particular neurophysiological characteristic may itself provide predictive information. Additionally, negative values associated with the fRonO and RonO spike bootstrap features were set to zero in both architectures.

For both architectures, missing contact-level measurements in B1 were replaced with the mean of the corresponding feature calculated across the available contacts within the same patient. In the external validation model, if no measurements were available for a particular feature within a patient, the missing values were replaced with zeros.

In the five-fold cross-validation model, this imputation procedure preceded the construction of patient-level predictors in B2. Consequently, the mean across all contacts, standard deviation across all contacts, and mean across resected contacts were calculated using both observed and imputed measurements. For patients without resected contacts, the resected-contact means were set to zero.

In the external validation model, the feature-specific resection ratios in B2 were calculated separately from the contact-level mean imputation procedure. Missing and non-finite neurophysiological measurements were assigned zero values before calculating the sums across resected contacts and all contacts. When the denominator was zero or near zero, the corresponding resection ratio was set to zero.

#### Feature Standardization

Following the handling of missing values, feature standardization was performed by subtracting the feature mean and dividing by its standard deviation, with both parameters estimated exclusively from the respective training partition.

For both architectures, the 39 neurophysiological features in B1 were standardized using measurements from genuine electrode contacts only. Stereotactic coordinates and the binary resection indicator retained their original input representations.

In the five-fold cross-validation model, the patient-level predictors in B2 were also standardized, except for summary statistics derived from stereotactic coordinates. In the external validation model, the feature-specific resection ratios were retained on their original scale. The three resection extent measures provided independently to B3 were not standardized in either architecture.

Throughout cross-validation, standardization parameters were estimated independently within each training partition and applied unchanged to the corresponding held-out patients. For external validation, the final standardization parameters were estimated using the complete development cohort and subsequently applied to the external evaluation cohort without re-estimation.

### Validation Strategies and Hyperparameter Optimization

With the architectural and preprocessing procedures established, two validation strategies were employed to assess predictive performance within the study population and generalizability across institutions.

For nested five-fold cross-validation, the complete study cohort (N = 121) was partitioned into five stratified folds to maintain approximately consistent proportions of seizure outcomes across folds. During each iteration, four folds were used for model development and the remaining fold was reserved for evaluation. Hyperparameter optimization was performed exclusively within each outer training partition using three-fold stratified cross-validation. This process was repeated until every patient had received an out-of-fold prediction from a model trained without that patient.

For external validation, the ZJU cohort (N = 72) served as the development population, while the combined TJU and UCLA cohorts (N = 49) served as the external evaluation population. Hyperparameter optimization was performed using five-fold stratified cross-validation within the development cohort. Following optimization, the final model was trained on all 72 ZJU patients and subsequently applied to the external cohort without additional training or hyperparameter adjustment.

Both validation procedures were repeated across ten random seeds to account for variability associated with model initialization, training, and cross-validation partitioning.

#### Hyperparameter Optimization Framework

Within the development partitions defined above, hyperparameter optimization was performed using customized implementations of the Hyperband algorithm within the Keras Tuner framework. Hyperband provides a computationally efficient approach to hyperparameter selection by initially evaluating candidate configurations over a limited number of training epochs and progressively allocating additional training epochs to the most promising configurations. For both architectures, the conventional Hyperband procedure was modified to evaluate candidate configurations using cross-validation rather than a single training-validation partition. This approach was adopted to reduce the dependence of hyperparameter selection on any individual partition of the relatively small patient cohort.

#### Optimization Objective and Selection of Training Duration

The objective of hyperparameter optimization was to maximize the area under the receiver operating characteristic curve (AUROC) calculated from pooled out-of-fold predictions. For each candidate hyperparameter configuration, separate models were trained across the respective cross-validation folds, with predicted probabilities recorded for held-out patients after every training epoch.

At each epoch, the predicted probabilities and corresponding seizure outcomes from all validation folds were combined to calculate a single AUROC. This differs from conventional cross-validation approaches in which AUROC is calculated independently within each fold and subsequently averaged. Pooling out-of-fold predictions allowed discrimination to be evaluated across the entire patient population undergoing hyperparameter optimization, rather than relying on performance estimates calculated from relatively small individual validation folds.

Each candidate configuration was ranked according to the highest pooled AUROC achieved across its evaluated training epochs. The epoch at which this maximum occurred was recorded alongside the corresponding hyperparameter configuration. Consequently, both the model hyperparameters and the number of training epochs were selected through the same optimization procedure, with a maximum training duration of 50 epochs. Following hyperparameter selection, a new model was initialized using the optimal configuration and trained on the complete training partition for the selected number of epochs.

#### Hyperparameter Optimization for Nested Five-Fold Cross-Validation

For the five-fold cross-validation model, Hyperband was implemented using a reduction factor of three, such that approximately one-third of the highest-performing candidate configurations advanced to subsequent rounds with increased training budgets. When a configuration advanced to a subsequent round, the corresponding models were reinitialized and trained for the newly allocated total number of epochs.

One complete Hyperband search was performed independently within each of the five outer training partitions. Across ten random seeds, this resulted in 50 independent hyperparameter optimization procedures. Patients assigned to the outer evaluation fold were excluded from all stages of hyperparameter and training-duration selection.

#### Hyperparameter Optimization for External Validation

Given the expanded hyperparameter search space of the external validation model, particularly the introduction of independently tunable convolutional kernel sizes and broader dropout ranges, additional modifications were made to the Hyperband algorithm to allow more extensive evaluation of candidate configurations.

First, the proportion of configurations advancing between successive Hyperband rounds was increased from approximately one-third to 75%, while retaining an epoch allocation factor of three. This modification was intended to reduce the likelihood of prematurely eliminating configurations that exhibited relatively poor performance during early training but could achieve superior discrimination with additional training epochs.

Second, rather than reinitializing models when a configuration advanced to a subsequent round, the trained model weights and optimizer states were preserved separately for each cross-validation fold. Training subsequently resumed from the preceding round, allowing the models to continue learning without repeating earlier training epochs. The highest pooled AUROC and corresponding epoch achieved across all preceding rounds were retained when evaluating the configuration.

Third, three complete Hyperband searches were performed within each random seed to provide broader exploration of the expanded hyperparameter search space. Across ten random seeds, this resulted in ten independent optimization procedures, each comprising three Hyperband searches. The external evaluation cohort was not used during hyperparameter optimization or training-duration selection.

#### Hyperparameter Search Spaces

The hyperparameter search spaces for both architectures are summarized below. The external validation model incorporated a broader range of convolutional filter counts, dense-layer dimensions, and dropout rates, in addition to independently tunable convolutional kernel sizes.

| **Hyperparameter** | **Five-fold cross-validation model** | **External validation model** |
| --- | --- | --- |
| Number of convolutional filters | 16–64 (step: 16) | 8–80 (step: 8) |
| Dense-layer units | 32–128 (step: 32) | 16–128 (step: 16) |
| First convolutional kernel size | Fixed at 3 | 1–5 (step: 1) |
| Second convolutional kernel size | Fixed at 3 | 1–5 (step: 1) |
| Spatial dropout rate | 0.1–0.3 | 0.1–0.3 |
| B1 dense projection dropout rate | 0.1–0.3 | 0.1–0.6 |
| B1 attention dropout rate | 0.1–0.3 | 0.1–0.6 |
| Final dense-layer dropout rate | 0.2–0.5 | 0.1–0.6 |
| Learning rate | 0.0001, 0.0003, 0.001 | 0.0001, 0.0003, 0.001 |

All dropout rates were evaluated in increments of 0.1.

### Model Training and Regularization

Throughout hyperparameter optimization and final model training, both architectures were trained using the Adam optimizer with a batch size of eight and a class-weighted binary cross-entropy loss function. To account for class imbalance, greater weight was assigned to the less prevalent outcome class, with class weights calculated independently within each training partition. Learning rates and training duration were determined through the hyperparameter optimization procedure described above.

Regularization was implemented at multiple stages of the network to mitigate overfitting. Within B1, spatial dropout was applied following each convolutional layer, randomly deactivating entire feature channels during training. Additional dropout was applied to the dense projections within the attention mechanism and to the attention scores before softmax normalization. Following concatenation of the three branch outputs, dropout was applied to the final hidden dense layer before the sigmoid output.

Both architectures employed the same regularization mechanisms, with the external validation model permitting broader dropout search ranges, as described in the preceding subsection. Dropout was active only during training and disabled during prediction.

### Ensemble Predictions and Classification Thresholds

To reduce variability associated with stochastic model training, predicted probabilities obtained across ten independent random seeds were averaged for each patient to generate a single ensemble prediction. Classification thresholds were determined using Youden’s J statistic (J = Sensitivity + Specificity − 1), which identifies the threshold that maximizes the combined sensitivity and specificity.

For the nested five-fold cross-validation model, classification thresholds were determined independently within each outer training partition using the pooled out-of-fold predictions generated during inner cross-validation. For each patient, the thresholds obtained from their respective outer training partitions across the ten random seeds were averaged. The patient’s ensemble predicted probability was then compared with this averaged threshold to generate a binary classification.

For the external validation model, out-of-fold predicted probabilities generated within the development cohort were first averaged across the ten random seeds. A single classification threshold was subsequently determined by maximizing Youden’s J statistic using these ensemble probabilities and the corresponding observed outcomes. This threshold was applied unchanged to the ensemble predicted probabilities of all patients in the external evaluation cohort.

Additional analyses were conducted for both models using a fixed classification threshold of 0.5 and a post-hoc threshold determined by maximizing Youden’s J statistic within the respective evaluation populations. Post-hoc optimization was performed to reflect how clinical decision thresholds may be refined as additional postoperative outcomes become available. As more patients undergo surgery, their observed outcomes provide further information regarding which predicted probabilities best distinguish seizure freedom from continued seizures. This approach also allows for the investigation of optimal classification thresholds across distinct demographic, etiological, and clinical subgroups. Although clinically informative, the resulting classification performance was considered exploratory because the same patients were used to determine and evaluate the threshold.

### Performance Evaluation

Predictive performance was assessed using both threshold-independent and threshold-dependent metrics. Model discrimination was evaluated using the area under the receiver operating characteristic curve (AUROC) and the area under the precision–recall curve (AUPRC), with the latter calculated using average precision. Classification performance was evaluated using accuracy, sensitivity, specificity, positive predictive value (PPV), negative predictive value (NPV), and F1-score under the classification threshold strategies described above.

To quantify uncertainty in these performance estimates, 95% confidence intervals were constructed using stratified patient-level bootstrapping of the ensemble predictions. Patients were sampled with replacement within each outcome class, preserving the original sample size and outcome distribution. Performance metrics were recalculated for each bootstrap sample, with confidence intervals defined by the 2.5th and 97.5th percentiles of the resulting empirical distributions. Training-derived and fixed classification thresholds were retained throughout resampling, whereas post-hoc Youden thresholds were independently optimized within each bootstrap sample to account for uncertainty in threshold selection. Because resampling was performed on ensemble predictions without model retraining, the resulting confidence intervals reflect uncertainty associated with patient sampling rather than variability arising from repeated model development.

Further details regarding confidence interval estimation and subgroup performance evaluation are provided in eMethods 4, while the assessment of probability calibration and subsequent recalibration procedures are described in eMethods 5.

**Justification of Deep Learning Model Architecture – Comparison with Support Vector Machine Approach**

We also asked whether the implemented deep learning strategy exhibits superior performance in labeling post-operative non-seizure-freedom as compared to a simpler support vector machine (SVM) trained and tested on the same resection ratio of the HFO/IES features in the 121-patient cohort. A binary SVM classifier was implemented in MATLAB (fitcsvm) to distinguish between negative (seizure-free) and positive (non-seizure-free) outcomes using pre-split training and external validation datasets. All input features were standardized to zero mean and unit variance (Standardize = true), with scaling parameters derived from the training set and automatically applied to the test set during inference. The model utilized a third order (cubic) polynomial kernel (KernelFunction = 'polynomial', default polynomial order q = 3), along with MATLAB's default regularization box constraint (C = 1) and kernel scale (1). Internal generalization performance was estimated on the training cohort via 5-fold cross-validation (crossval), with cross-validated accuracy computed as the complement of the k-fold misclassification rate (kfoldLoss) and in external validation training on the Chinese patient cohort and testing on the USA patient cohort. For external evaluation, the SVM trained on the full training set was applied to the held-out test set (predict) to obtain binary class predictions—thresholded at the default decision boundary score of 0—and continuous classification scores for the positive class. Finally, threshold-independent discriminative performance was assessed by generating a receiver operating characteristic (ROC) curve and computing the AUROC curve from the positive-class decision scores (perfcurve). In 5-fold CV this approach yielded an AUROC curve of 0.67, and in geographic external validation an AUROC curve of 0.60. By comparison, the 3-branch CNN described in eMethods 3 exhibited higher AUROC curve values than these SVM point estimates. Moreover, the architecture of the 3-branch CNN is conducive to virtual/counterfactual surgery experiments because Branch-1 accounts for measures of HFO/IES features at the individual electrode contact level. Whereas the SVM, explicitly utilizes resection ratios of the features derived across all the contacts.

**eMethods 4. Subgroup Robustness Analysis: ROC, Precision–Recall Gain, and Classification Metric Comparisons**

*Stratified Patient-Level Bootstrap Framework and Correlated Subgroup Handling*

To evaluate model generalizability and algorithmic fairness across clinical subpopulations, we performed an exploratory subgroup robustness analysis across prespecified demographic, etiological, and clinical subgroups. For each patient, out-of-fold predicted probabilities from the CNN in nested 5-fold cross-validation (N = 121) and external validation predicted probabilities (trained on ZJU, n = 72; tested on UCLA/TJU, n = 49) were averaged across the 10 random initialization seeds to yield a single ensemble probability per patient.

Uncertainty quantification and between-subgroup hypothesis testing were performed using 2,000-iteration non-parametric stratified patient-level bootstrap resampling. Within each bootstrap iteration, patients were resampled with replacement separately within the seizure-free (Engel class I, Y = 0) and non-seizure-free (Engel classes II–IV, Y = 1) outcome strata, strictly preserving the empirical sample size and outcome prevalence of each subgroup. When comparing mutually the unpaired clinical cohorts stratified resampling was executed independently within each cohort.

*Between-Subgroup Discrimination (AUROC) and Unpaired Two-Sample DeLong Tests*

Within each clinical stratum, overall discriminative ability was quantified using the area under the receiver operating characteristic curve (AUROC). Because receiver operating characteristic curves evaluate sensitivity (true-positive rate) and 1 − specificity (false-positive rate) conditionally within each ground-truth outcome class, AUROC is mathematically invariant to differences in baseline surgical failure prevalence across subgroups. Between-subgroup differences in discrimination (ΔAUROC = AUROC₁ − AUROC₂) were evaluated primarily using the 2,000-iteration stratified bootstrap distribution, which accommodates smaller subgroup sample sizes (n < 40) without relying on large-sample normality assumptions.

The exclusively unpaired clinical cohorts used bootstrap AUROC comparisons supplemented by the analytical unpaired two-sample DeLong test^12^. Because non-overlapping patient cohorts yield statistically independent empirical ROC curves, the covariance between their estimated AUROC values is strictly zero, and the variance of the between-group difference simplifies to the sum of the two individual cohort variance estimates. Each cohort's AUROC variance was estimated non-parametrically via Mann–Whitney U-statistic structural components calculated across non-seizure-free cases and seizure-free controls, accounting for within-subgroup event and non-event sample sizes. A two-sided asymptotic Z-statistic was then computed by dividing the observed difference in AUROC by the square root of the summed cohort variances and evaluated against the standard normal distribution.

*Baseline Prevalence-Adjusted Precision–Recall Gain (ΔGain)*

Unlike ROC curves, precision–recall (PR) curves depend directly on the positive class event rate because precision (positive predictive value) is a function of the baseline prevalence of postoperative non-seizure freedom (π = P(Y = 1)). In epilepsy surgery cohorts, baseline surgical failure rates vary substantially across clinical and anatomical subgroups; for example, neocortical resections typically exhibit higher rates of persistent postoperative seizures than mesial temporal resections. Because the expected area under the precision–recall curve (AUPRC) of an uninformative random classifier equals the cohort's baseline event prevalence (π), a naive comparison of raw AUPRC values between subgroups with unequal failure rates is confounded by baseline prevalence and artificially favors the higher-prevalence cohort. To isolate true algorithmic discrimination above chance and eliminate baseline prevalence confounding, precision–recall performance within each subgroup k was quantified as the standardized baseline-adjusted precision–recall gain (Gain_k = (AUPRC_k − π_k)/(1 − π_k)) where π_k denotes the empirical prevalence of persistent postoperative seizures in subgroup k. Because AUPRC exhibits non-linear step dynamics and lacks a closed-form U-statistic covariance estimator analogous to DeLong's test, between-subgroup differences in precision–recall performance were evaluated using the difference in prevalence-adjusted gain, defined as ΔGain = (AUPRC₁ − π₁)/(1 − π₁) − (AUPRC₂ − π₂)/(1 − π₂), across the 2,000 stratified patient-level bootstrap iterations.

*Threshold-Dependent Classification Metrics, Confidence Intervals, and Empirical p-Values*

To evaluate threshold-dependent binary classification performance across clinical strata, patient-level ensemble probabilities were dichotomized into predicted seizure-free and non-seizure-free outcomes to compute accuracy, sensitivity, specificity, positive predictive value (PPV), negative predictive value (NPV), and F1-score. For 3-branch CNN 5-fold cross-validation, binary classifications were evaluated using exploratory post-hoc Youden's J thresholds (J = Sensitivity + Specificity − 1) derived independently for the full 121-patient cohort and within each individual demographic, etiological, and clinical subgroup, alongside evaluations at the prespecified threshold. For external geographic validation, binary classifications across the full cohort and all subgroups were evaluated using the single locked probability threshold established during model development.

Across all evaluated metrics—including AUROC, AUPRC, standardized prevalence-adjusted PR gain, and the six threshold-dependent classification metrics—two-sided 95% confidence intervals for within-subgroup point estimates and between-subgroup differences (ΔMetric = Metric₁ − Metric₂) were obtained from the 2.5th and 97.5th percentiles of the 2,000-iteration stratified bootstrap distributions.

Two-sided empirical bootstrap $p$-values ($B=2,000$ replicates) for subgroup differences ($\Delta\text{Metric}=0$) were calculated by mean-centering the bootstrap distribution at zero and computing $\left( k+1 \right)/\left( B+1 \right)$, where $k$ is the number of replicates in which $|\Delta\text{Metric}_{b}-\overline{\Delta\text{Metric}}|\geq|\Delta\text{Metric}_{\text{obs}}|$. Where:

| $B$ | Total number of bootstrap resamples (2,000). |
| --- | --- |
| $\text{ΔMetric}_{\text{obs}}$ | The actual difference in the performance metric (e.g., AUROC) between the two subgroups in the original dataset. |
| $\text{ΔMetric}_{b}$ | The difference in the performance metric between the two subgroups in a single bootstrap replicate $b$ (for $b\text{ = 1, …, }B$). |
| $\overline{\text{ΔMetric}}$ | The mean of $\text{ΔMetric}_{b}$ across all 2,000 replicates. Subtracting this from each $\text{ΔMetric}_{b}$ shifts the bootstrap distribution so it is centered at 0, representing the null hypothesis of no subgroup difference. |
| $k$ | The count of zero-centered bootstrap replicates whose absolute difference is at least as large as the observed absolute difference ($\left\vert\text{ΔMetric}_{\text{obs}} \right\vert$). |
| $\text{+1}$(numerator & denominator) | A finite-sample continuity correction that counts the observed dataset itself as one replicate, ensuring the empirical $p$-value is never exactly 0 (minimum possible $p\text{ = 1/2001 ≈ 0.0005}$). |

**eMethods 5: Probability Calibration and Recalibration**

*Data, Outcome Definition, and Ensemble Predictions.*

Probability calibration was evaluated for binary postsurgical seizure outcome (1 = not seizure free, Engel class > I; 0 = seizure free, Engel class I) in two settings. Internal 5-fold cross-validation (N = 121; 53 not seizure free, observed rate 0.438), repeated across 10 random seeds; each patient received one out-of-fold predicted probability per seed from the fold model that excluded that patient during training. Geographic external validation trained on the ZJU development cohort (N = 72; 28 not seizure free, observed rate 0.389) and applied without retraining to the US cohort (N = 49; 25 not seizure free, observed rate 0.510; UCLA N = 7, TJU N = 42), again across 10 random seeds. The 10-seed ensemble probability was the mean of the 10 seed-level predicted probabilities for each patient, identical to the ensemble used for discrimination analyses. Predicted probabilities were clipped to [10⁻⁶, 1 − 10⁻⁶] before computing the logit linear predictor, LP = ln[p̂/(1 − p̂)]. Any seed-level adjustment (analytical class-weight correction or logistic recalibration) was applied to each seed’s model separately on the logit scale before transforming back to the probability scale and averaging across the 10 seeds.

*Prediction Versions Evaluated.*

(a) *Original CNN outputs:* unadjusted predicted probabilities averaged over the 10 seeds. (b) *Analytically class-weight-corrected outputs:* all models were trained with balanced class weights (w*c* = N/[2n*c*], scikit-learn compute_class_weight('balanced')), which shifts predicted logits upward by ln(w₁/w₀), where w₁/w₀ equals the ratio of non-events to events in that model’s training set. This shift was subtracted from each model’s predicted logit before 10-seed averaging (corrected LP = LP − ln[w₁/w₀]). In internal 5-fold cross-validation, w₁/w₀ was computed separately for each of the 50 seed-fold training sets (w₁/w₀ = 1.256–1.310; logit shift −0.228 to −0.270). In external validation, each seed’s final model was trained on all 72 ZJU patients (w₁/w₀ = 44/28 = 1.571; logit shift −0.452), as recorded in each seed’s training manifest. (c) *Logistically recalibrated outputs (external validation only):* for each seed, recalibration parameters were estimated by maximum-likelihood logistic regression strictly on that seed’s ZJU out-of-fold development predictions (N = 72) and applied unmodified to that seed’s external US predictions before 10-seed averaging. Two specifications were evaluated: (c1) intercept-plus-slope recalibration, logit P(y = 1) = a + b · LP (across the 10 seeds, slope b ranged from −0.331 to 0.355, mean 0.102; intercept a ranged from −0.515 to −0.307, mean −0.421), and (c2) intercept-only recalibration with LP entering as a fixed offset of unit slope, logit P(y = 1) = a + LP (intercept a ranged from −3.278 to −0.094, mean −0.691). Internal logistic recalibration was not performed, because fitting and evaluating recalibration parameters on the same 121 out-of-fold predictions yields apparent performance (intercept 0, slope 1 and O/E 1) by construction; a valid internal estimate would require nested inner-fold predictions.

*Calibration Measures, Bootstrap Confidence Intervals, and Spline Curves.*

Calibration-in-the-large was calculated as O/E = ∑y*i* / ∑p̂*i* (ideal 1; values > 1 indicate under-prediction and values < 1 over-prediction), where O = ∑y*i* is the number of observed surgical failures and E = ∑p̂*i* is the sum of predicted probabilities. 95% CIs were computed with the Riley et al. (2021) formula, CI = (O/E) · exp[±1.96 · √((1 − φ)/(Nφ))], where φ = O/N, and verified against an ordinary patient-level bootstrap CI. The calibration intercept (logit P(y = 1) = a + LP, ideal 0; positive values indicate under-prediction) and calibration slope (logit P(y = 1) = a + b · LP, ideal 1; values < 1 indicate overly extreme predictions) were fitted by Newton-Raphson maximum likelihood with Wald 95% CIs. Overall probability accuracy was quantified by the Brier score, mean[(p̂*i* − y*i*)²] (ideal 0), and the scaled Brier score, 1 − Brier/[π(1 − π)], where π is the observed event rate (0 = no better than assigning every patient the observed event rate; 1 = perfect). Flexible calibration curves were estimated by logistic regression of the observed outcome on a restricted cubic spline of LP with 3 knots at the 10th, 50th and 90th percentiles of LP, plotted between the 5th and 95th percentiles of predicted risk without decile grouping. Non-parametric 95% CIs for the Brier score, scaled Brier score, the O/E bootstrap check and pointwise calibration-curve bands were obtained from an ordinary (unstratified) patient-level bootstrap of 2,000 resamples (2.5th and 97.5th percentiles; random seed 20261112), treating the training class-weight shifts and ZJU recalibration parameters as fixed.

**eMethods 6. SHapley Additive exPlanations (SHAP) Feature Attribution Analysis**

*Out-of-Fold Attribution Framework and Explained Model Output*

To quantify the marginal contribution of the individual HFO features, stereotactic coordinates, and surgical resection parameters to postoperative seizure outcome predictions, SHapley Additive exPlanations (SHAP) analysis^13^ was performed for the 3-branch CNN across the 121-patient nested stratified 5-fold cross-validation cohort. (No SHAP attributions were computed in the external validation setting). Because the nested 5-fold cross-validation was repeated across 10 independent random seeds, model training yielded 50 distinct trained networks (10 seeds × 5 outer folds). To prevent in-sample attribution bias, each patient was evaluated strictly out-of-fold using only the 10 trained models (one per random seed) in which that patient belonged to the held-out outer test partition, yielding 1,210 total patient-level explanations (121 patients × 10 seeds).

Feature attributions were computed using the SHAP permutation explainer (shap library, v0.41.0) with 10 antithetic permutations per patient (corresponding to 861 model evaluations per explanation). Rather than explaining the bounded post-sigmoid probability, the explained model output was specified as the network's pre-sigmoid logit (linear predictor, LP = ln[P / (1 − P)]), extracted immediately prior to the terminal Dense(1, activation='sigmoid') output activation. Because persistent postoperative seizures (Engel classes II–IV) were encoded as the positive class (Y = 1), positive signed SHAP values indicate that a feature increases the log-odds of postoperative non-seizure freedom (surgical failure), whereas negative signed SHAP values indicate that a feature shifts the prediction toward postoperative seizure freedom (Engel class I).

*Definition of Linked Multi-Branch Coalition Players*

The three-branch CNN utilized a late-fusion architecture, Branch 1 processes contact-level tensors of HFO features and MNI coordinates (n=42) concatenated with the resected labels through two 1D convolutional layers and a masked self-attention pooling mechanism. Branch 2 processes patient-level summary statistics derived directly from those same contact-level features, including the cross-contact mean, cross-contact standard deviation, and resected-contact mean, plus 3 global resection summary counts: total implanted contacts with at least one HFO/IES, how many of these contacts were resected, and thefraction resected); and Branch 3 processes these same three global resection summary metrics. The three branch representations are concatenated and passed through a dropout-regularized dense layer to generate the final output.

Because the patient-level summary features in Branch 2 are deterministic mathematical functions of the per-contact inputs in Branch 1, perturbing Branch 1 and Branch 2 independently would violate feature dependencies and create unphysical synthetic patient states. Therefore, SHAP credit was distributed across 43 (39 HFO, 3 MNI coordinates, and resected label) unified feature groups ("players") that spanned branches simultaneously:

**42 Individual Electrode- and Patient-Level Feature Players (3 Stereotactic Coordinates + 39 Neurophysiological HFO/IES Biomarkers):** Each of the 39 neurophysiological HFO/IES biomarkers and each of the 3 stereotactic coordinates (x, y, z; retained in their unscaled physical MNI coordinates in Branch 1 and unscaled summary entries in Branch 2) was defined as a single unified SHAP player spanning both Branch 1 and Branch 2. Consequently, each feature's SHAP value quantifies its combined marginal contribution through both the contact-level convolutional-attention pathway (Branch 1) and the patient-level dense summary pathway (Branch 2).

**The Grouped Resection-Information Player:** A single composite player jointly controlled all surgical resection indicators across all three branches: the per-contact binary resection vector (resected_input in Branch 1), for the three resection extent entries branch 2 and 3

*Coalition Masking and Stratified Background Reference Distribution*

The baseline reference distribution consisted of 25 patients sampled from the full 121-patient cohort in exact proportion to the empirical outcome prevalence (11 non-seizure-free [Engel classes II–IV] and 14 seizure-free [Engel class I]). To ensure consistency across the 50 trained models while preventing data leakage, the same 25 background patients were utilized for every model evaluation, with their non-coordinate contact-level and aggregate features standardized using the StandardScaler parameters fit strictly on that specific model's outer-training fold.

During permutation sampling for a given test patient, the sequence length padding and binary contact validity mask were held fixed to the explained patient's own implanted electrode count. When one of the 42 coordinate or HFO/IES features was included ("present") in a coalition, the network received the explained patient's own per-contact values for that feature in Branch 1 simultaneously with the explained patient's own corresponding cross-contact mean, standard deviation, and resected-contact mean in Branch 2. When that feature was excluded ("absent") from a coalition, both pathways were jointly replaced using values from a background patient: each genuine contact slot in Branch 1 was populated by randomly drawing a real (unpadded) electrode contact from the background patient, while the corresponding three summary entries in Branch 2 were replaced by that background patient's own precomputed summary statistics. Analogously, when the grouped resection-information player was excluded from a coalition, the per-contact resection flags in Branch 1 and the global resection counts/fractions in Branches 2 and 3 were jointly replaced with those of the background patient. For each evaluated coalition, the coalition value was computed as the model's mean predicted logit across all 25 background patients.

*Seed Ensembling and Global Feature Importance*

Because logits are additive on the log-odds scale, each patient's 10 out-of-fold signed SHAP attribution vectors (one per random seed) were averaged across the 10 seeds in logit space to yield a single stable, ensemble-averaged signed SHAP value per feature for each of the 121 patients. Global feature importance across the cohort was subsequently quantified for each of the 43 players as the mean across all 121 patients of the absolute seed-averaged SHAP value (mean |SHAP|).

*Data Architecture, Cohort Stratification, and Sub-Cohort Filtering for Subgroup Directionality Analysis*

To characterize neurophysiological phenotypes and determine whether the 3-branch CNN relied on distinct interictal HFO biomarkers across demographic, etiological, and clinical subgroups, our comparative SHAP attribution and physical HFO directionality pipeline integrated three primary data structures across N = 121 patients (11,842 intracranial electrode contacts) who underwent SEEG monitoring and subsequent epilepsy surgery: (1) the patient-level seed-averaged signed SHAP attribution matrix (121 patients × 39 HFO and IES features); (2) the patient-level clinical metadata; and the 3-branch CNN classification tables containing both outcome and correct vs. incorrect prediction; and (3) the electrode-level physical 39 HFO/IES feature table.

*Patient-Level Aggregation of Physical HFO Biomarkers*

For each patient and each of the 39 neurophysiological HFO/IES features, a patient-level physical biomarker value is calculated as the arithmetic mean of the measurements across that patient's implanted electrode contacts. These patient-level summary values are subsequently used for parametric and non-parametric statistical comparisons across clinical subgroups.

*Multivariable Non-Parametric Rank Regression for Signed SHAP Attributions*

Patient-level signed SHAP attributions quantify both the magnitude and direction of each feature's contribution to the neural network's log-odds prediction of postoperative non-seizure freedom versus seizure freedom. Because signed SHAP distributions exhibit skewness and heavy tails across patients, the attribution values for each feature within the evaluated cohort are converted into fractional tied ranks, which assigns the average rank to tied observations. Descriptive group centrality is summarized using both the group mean rank and the raw median signed SHAP value.

To determine whether SHAP attributions differ across clinical subgroups while controlling for potential confounding by postoperative seizure outcome and model classification accuracy, two ordinary least squares linear regression models (using fitlm in MATLAB) are fit for each of the 39 HFO biomarkers:

***Interaction Model (Omnibus Main Effect Specification)***

The first model regresses the signed SHAP ranks on demographic, etiological, or clinical subgroup (comprising two or three categorical levels), model classification accuracy (accurate versus inaccurate CNN prediction), true postoperative surgical outcome (seizure-free versus non-seizure-free), and the interaction term between clinical subgroup and model classification accuracy. The omnibus p-value for the clinical subgroup factor is derived from a Type III analysis of variance (ANOVA) F-test.

***Full-Rank Marginal Main-Effects Model (Pairwise Contrast and Rank-Deficiency Safeguard)***

In analyses where a clinical subgroup contains only accurately classified patients (100% classification accuracy, resulting in zero misclassified cases in that stratum), the cross-tabulation of clinical subgroup by classification accuracy contains an empty cell. Because the interaction term cannot be estimated when a subgroup lacks misclassified observations, the interaction model's design matrix becomes rank-deficient. To guarantee estimable, full-rank adjusted pairwise comparisons across all clinical stratifications, an additive marginal main-effects model is also fit. This model includes the main effects of clinical subgroup, model classification accuracy, and postoperative surgical outcome without the interaction term, and its omnibus effect is evaluated using a Type III ANOVA F-test.

*Adjusted Pairwise Rank Contrasts and Directionality Assignment*

For a clinical factor with multiple ordered subgroup levels, all possible pairwise group comparisons are evaluated using the marginal main-effects model. When comparing a given subgroup directly against the baseline reference subgroup, the adjusted rank difference and its corresponding two-sided t-test p-value are extracted directly from the estimated regression coefficients. For comparisons between two non-reference subgroups in three-group analyses (such as comparing neocortical seizure onset zones against combined mesial temporal and neocortical seizure onset zones), the adjusted rank difference is calculated as the difference between their respective regression coefficients, and statistical significance is assessed using a linear contrast F-test (via MATLAB's coefTest function). A positive adjusted rank difference indicates that the comparison group exhibits higher (more positive) signed SHAP attributions than the reference group, shifting model predictions toward postoperative non-seizure freedom. Conversely, a negative adjusted rank difference indicates lower (more negative) signed SHAP attributions in the comparison group relative to the reference group, shifting predictions toward postoperative seizure freedom.

**Parametric and Non-Parametric Physical Biomarker Inference and Multiple-Testing Control**

For each clinical subgroup and HFO biomarker, the patient-level physical means are used to calculate the subgroup mean, sample standard deviation, standard error of the mean, and exact two-sided 95% confidence interval based on the Student's t-distribution. Zero (i.e., missing) values were excluded and the analyses of the patient-level physical means focused on the RonO features with no or fewest missing values. Omnibus differences in physical biomarker values across two or more clinical subgroups are evaluated using both a parametric one-way ANOVA and a non-parametric Kruskal–Wallis test. For every pairwise subgroup comparison, three physical contrast metrics are computed: (1) the unstandardized difference between the subgroup means; (2) Satterthwaite's two-sample Welch t-test assuming unequal variances, which yields both a two-sided p-value and the 95% confidence interval for the difference in means; and (3) the non-parametric two-sided Wilcoxon–Mann–Whitney rank-sum test.

To control the false discovery rate across all 39 evaluated HFO biomarkers, the omnibus SHAP p-values (from both the interaction and marginal regression models) and the omnibus physical biomarker p-values (from both the one-way ANOVA and Kruskal–Wallis tests) are adjusted for multiple comparisons using the Benjamini–Hochberg step-up procedure. In this procedure, non-missing p-values across the 39 features are ranked in ascending order, scaled by the ratio of the total number of features to each p-value's rank index, and sequentially adjusted to maintain monotonicity before being mapped back to their original feature indices. Biomarkers demonstrating an unadjusted omnibus SHAP p-value below 0.05 in either the interaction or marginal model (with false discovery rate significance defined as an adjusted q-value below 0.05) are retained and exported to a summary results spreadsheet.

**eMethods 7. Quantifying Confounding Effects of Temporal and Spatial Sampling on CNN Classification Accuracy**

To evaluate whether temporal or spatial sampling biased the three-branch CNN's accuracy in classifying post-operative seizure outcome from HFO features, we fitted binomial generalized linear models (GLMs) with a logit link function in MATLAB (N = 121). For temporal sampling, we first modeled binary classification accuracy (correct) as a function of recording duration (i.e., number of 10 minute “blocks” of processed intracranial EEG data and the number of multiple “nights” of recording data) and their multiplicative interaction (logit(correct) ~ 1 + blocks * nights). We then evaluated nested additive main-effects (logit(correct) ~ 1 + blocks + nights) and univariate duration-only (logit(correct) ~ 1 + blocks) models. To assess spatial sampling, we tested the association between the number of implanted intracranial electrode contacts in each patient and correct outcome classification using both a univariate binomial GLM (logit(correct) ~ 1 + electrode) and a non-parametric two-sided Wilcoxon rank-sum test comparing contact counts between correctly and incorrectly classified patients.

**Supplemental Data: eResults**

eResults 1. **Detailed Probability Calibration and Recalibration Metrics Internal 5-Fold Cross-Validation Calibration**

*Internal 5-fold cross-validation.*

Among 121 patients (O = 53; observed rate 0.438), unadjusted ensemble probabilities slightly over-predicted surgical failure (E = 57.7, mean predicted risk 0.477; O/E = 0.92, 95% CI 0.75–1.12; calibration intercept −0.23, 95% CI −0.66 to 0.20), consistent with the upward logit shift introduced by balanced class weights. Analytical class-weight correction eliminated this shift, yielding near-ideal calibration-in-the-large (E = 54.1, mean risk 0.447; O/E = 0.98, 95% CI 0.80–1.20; intercept −0.05, 95% CI −0.48 to 0.38) and the lowest internal Brier score (0.231, 95% CI 0.185–0.276; scaled Brier 0.060). Because the correction is a constant shift on the logit scale, it did not change the calibration slope, which remained 0.47 (95% CI 0.20–0.74) for both versions, indicating overly extreme probability estimates (Figure e1A; Table e3).

*External US validation.*

Among 49 US patients (O = 25; observed rate 0.510), unadjusted ensemble probabilities had a calibration slope close to unity (0.82, 95% CI 0.09–1.56) with modest under-prediction of surgical failure (E = 21.1, mean predicted risk 0.430; O/E = 1.19, 95% CI 0.90–1.56; intercept 0.38, 95% CI −0.23 to 0.99). The unadjusted predictions also had the lowest external Brier score (0.231, 95% CI 0.179–0.284) and the highest scaled Brier score (0.076). Class-weight correction lowered all predictions and therefore increased under-prediction (E = 17.9, mean risk 0.365; O/E = 1.40, 95% CI 1.06–1.84; intercept 0.70; slope 0.86; Brier score 0.244), as expected given that the US failure rate exceeded the ZJU development rate (Figure e1B; Table e3).

*External recalibration on ZJU development data.*

Neither logistic recalibration specification improved external calibration (Figure e1C; Table e3). Intercept-only recalibration (c2) preserved a slope near unity (0.97, 95% CI 0.16–1.78) but, like class-weight correction, shifted predictions toward the lower ZJU event rate and increased under-prediction (E = 17.2, mean risk 0.351; O/E = 1.45, 95% CI 1.11–1.91; intercept 0.76; Brier score 0.245). Intercept-plus-slope recalibration (c1) performed poorly: the slopes estimated on ZJU out-of-fold predictions were small and unstable across seeds (mean 0.102; range −0.331 to 0.355), which compressed the recalibrated US probabilities into a narrow range (mean risk 0.396). As a result, the external calibration slope could not be estimated reliably (1.60, 95% CI −1.69 to 4.90), under-prediction persisted (O/E = 1.29, 95% CI 0.98–1.70), and overall accuracy was the poorest of all versions (Brier score 0.259, 95% CI 0.226–0.290; scaled Brier −0.035).

*Interpretation.*

Internally, overall risk was accurately estimated after class-weight correction, but individual predictions were too extreme. Externally, the model probabilities transferred with a slope near unity but under-predicted failure, reflecting the higher surgical failure rate in the US cohort (51.0%) than in the ZJU development cohort (38.9%). Because every adjustment derived from development data moved predictions toward the ZJU event rate, none could correct this difference;

local intercept updating and slope recalibration when larger validation samples are available are required before predicted point probabilities are explicitly used prospectively.

eResults 2. **Global SHAP Feature Attribution Hierarchy and Stratified HFO Biomarker Directionality**

In global SHAP importance analysis across the 121-patient cohort (mean |SHAP| in logit space), the grouped surgical resection-information player ranked first in overall predictive importance, followed by the stereotactic x, y, and z coordinates (ranked 2nd, 3rd, and 4th, respectively), which together accounted for 68.8% of total mean |SHAP| attribution across all 43 players, with the remaining 31.2% distributed across the 39 HFO/IES features. The predominance of stereotactic coordinates and resection status alongside HFO and spike attributions indicates that predicted outcome depends on precise anatomical targeting of epileptogenic tissue rather than sheer resection extent, consistent with prior evidence that larger resection volumes alone do not improve post-operative seizure freedom^14,15^.

*Comparison of MRI-Lesional vs. MRI Non-Lesional Epilepsy*

Across the 39 evaluated HFO biomarkers, ripple-on-oscillation (RonO) peak spectral power extreme value (z=3) demonstrated a significant, false discovery rate (FDR)–surviving difference in SHAP attribution directionality between patients with MRI-lesional epilepsy ($n=70$) and those with MRI non-lesional epilepsy ($n=51$) in multivariable rank-based linear regression models adjusting for post-operative seizure outcome and model classification accuracy (marginal model $p=7.90\times{10}^{-4}$, $\text{FDR }q=0.0154$; interaction model $p=7.84\times{10}^{-4}$, $\text{FDR }q=0.0153$). Specifically, MRI-lesional patients exhibited significantly more negative signed SHAP attributions—shifting 3-branch CNN predictions toward post-operative seizure freedom (coded as $0$)—compared with MRI non-lesional patients (median $\text{SHAP }-0.0045$ vs. $0.0211$; mean signed rank $54.94$ vs. $78.58$; adjusted rank difference $-23.77$ ranks), paired with significantly higher patient-level physical RonO_power_pk_z=3 values across active contacts (mean $6.25\pm0.25$ [$95\%\text{ CI }6.20\text{–}6.30$] vs. $6.14\pm0.15$ [$95\%\text{ CI }6.09\text{–}6.20$]; mean difference $+0.104$ [$95\%\text{ CI }0.028\text{–}0.180$]; Welch two-sample $t$-test $p=0.0078$, Mann-Whitney $U$ test $p=0.0108$). Other HFO/IES features showed no significant differences. Interpreted together, these findings indicate that epileptogenic networks in MRI-lesional patients physically generate higher extreme RonO spectral power, and resecting these high-power RonO-generating contacts drives the model toward predicting post-operative seizure freedom ($0$), whereas lower baseline RonO extreme power in MRI non-lesional patients is associated with positive SHAP attributions favoring post-operative seizure recurrence.

**eTables**

### Table e1: Patient characteristics in the study cohort. Abbreviations M: male, F: female, L: left, R: right, N/A: not applicable, ATL: anterior temporal lobectomy, MT(L): mesial temporal lobe, MTS: mesial temporal sclerosis, TPO: temporal-parieto-occipital; SMA: supplementary motor area, TBI: traumatic brain injury, LOC: loss of consciousness, RNS: responsive neurostimulator, VNS: vagal nerve stimulator, SUDEP: sudden unexpected death in epilepsy, @: time to last follow up.

| **ID/ sex** | **MRI** | **PET (hypometabolic)** | **iEEG clinical consensus SOZS** | **Surgery** | **Path.** | **Outcome** |
| --- | --- | --- | --- | --- | --- | --- |
| I001 F | Negative | L temporal | L MT | modified L ATL | Gliosis | Engel IA@24 months |
| I008 F | post L ATL | N/A | L middle temporal gyrus | modified L temporal lobectomy | Gliosis | Engel 1A @48 months |
| I018 M | Negative | Normal | Right insula, cuneus, inferior and middle frontal gyrus | R. Frontal lobe resection | Gliosis | Engel IA@24 months |
| 4122 M | Negative | R temporal | R Inferior temporal gyrus | modified R temporal lobectomy | Gliosis | Engel IA@24 months |
| 4124 F | L MTL whitematter hyperintensity | Normal | R SMA | R frontal lobe resection | FCD | Engel IA@24 months |
| 4145 M | Negative | Normal | L cingulate gyrus, medial frontal gyrus, middle frontal gyrus, superior frontal gyrus | L frontal lobectomy | FCD | Engel IA@40 months |
| 4166 F | Encephalomalacia | L temporal | L MT, uncus, superior temporal gyrus, frontal lesion | L temporal and frontal lobe resection | Gliosis | Engel IB@42 months |
| IO12 F | 1 cm pineal cyst | R lateral temporal | L MT | Modified L temporal lobectomy | Gliosis | Engel IIB@24 months |
| IO05 M | prior hippocampal sparing temporal lobectomy | N/A | R anterior cingulate, MT, uncus | R ATL | Gliosis | Engel IVB@40 months |
| 453 M | T2 hyperintensity in R temporal pole > L frontal pole. Inferior portion of R temporal pole with blurred gray-white matter border | R temporal | R MT | R anterior ATL | FCD IIb | Engel IA@60 months |
| 456 F | Negative | R temporal | Bilateral MT, middle temporal gyrus R>L | modified R ATL | Gliosis | Engel IVC@48 months |
| 462 M | left superior temporal gyrus encephalomalicia | L parieto-occipital | L temporal neocortical, L frontal | modified L ATL hippocampal sparing | Gliosis | Engel IV@6 months then RNS placed and revised |
| 466 F | Negative | L temporal | R fusiform gyrus, superior temporal gyrus, uncus | R ATL | MTS | Engel IB@35 months |
| 473 F | L MTS, extra-temporal T2 periventricular nodular heterotopia, right frontal T2 | L temporal and frontal | L MT, fusiform gyrus, uncus | L MT LITT | N/A | Engel IIIΑ@18 months |
| 477 F | left MTS | R temporal | R MT | R ATL | Gliosis | Engel IB@31 months |
| 469 M | left MTS | normal | L MT | L ATL | gliosis hippocampal sclerosis | Engel IIIA@63 months |
| IO21 F | Prior R. ATL | N/A | Right orbitofrontal cortex. | R. Frontal lobe resection | hippocampal sclerosis, cortical dysplasia | Engel IVB@24 months |
| 4110 F | Encephalomalacia | Normal | L inferior frontal gyrus, insula, МТ | L temporal lobe and insula resection | Gliosis | SUDEP @6 weeks |
| IO23 M | Left temporal T2 hyperintensity with mild enhancement | N/A | Bilateral MT, right lateral temporal | L temporal lobectomy, | Gliosis | Engel IVB@24 months, subsequent placement of anterior thalamic DBS |
| IO13 M | R parietal lobe resection | R parietal and R occipital | R insula, precuneus, middle occipital gyrus, superior parietal lobule, superior occipital gyrus, superior temporal gyrus, middle temporal gyrus | R parietal resection | gliosis | Engel ΙΙΙΑ@18 months |
| IO15 M | L posterior fossa arachnoid cyst, R ATL | R temporal | L MT, R cingulate, post. cingulate, mesial frontal, precuneus | R anterior cingulate LITT | gliosis | Engel IVB@36 months |
| I019 M | Prior R parietal resection | R parietal and occipital hypometabolism | R parietal lobe | R. Parietal lobe resection | Gliosis | Engel IVB@36 months |
| TJU01 F | Negative | mild bitemporal | L MT | L ATL | gliosis | Engel IA@24 months |
| TJU03 M | Negative | R anterior temporal | R temporal | R ATL | gliosis | Engel IC@60 months |
| TJU04 M | Negative | L temporal | L MT | L MT LITT | N/A | Engel IC@60 months |
| TJU05 F | Bilateral periventricular nodular heterotopia, right insular polymicrogyria | R MT | R amygdala, R posterior basal-temporal and angular gyrus | R ATL | gliosis | Engel IA@48 months |
| TJU06 M | Left hippocampal inversion | L temporal | L MT | L ATL | gliosis | Engel IC@60 months |
| TJU08 M | Polymicrogyria involving the bilateral parieto-occipital regions. Gray matter heterotopia along left lateral ventricle | N/A | L posterior periventriclar polymicrogyria and L temporal neocortex | Parieto-Occipital Lesion LITT | N/A | Engel IIA@48 months |
| TJU09 F | Mild hyperintensity in the left amygdala. | L MT | L insular and orbitofrontal | L insular and orbitofrontal resection | gliosis | Engel IA@60 months |
| TJU10 M | L mild hippocampal atrophy, bilateral hippocampal cysts. | subtle L temporal | L MT | L ATL | gliosis | Engel IA@18 months |
| TJU11 M | Prior right temporal lobectomy sparing the hippocampus | R temporal | R hippocampus | R ATL | gliosis | Engel IC@36 months |
| TJU12 M | R amygdala asymmetry suggesting cortical dysplasia or hamartoma | R temporal | R MT and temporal neocortex | R ATL | gliosis | Engel 1A@18 months |
| TJU13 M | Prior L ATL and revision | N/A | L orbitofrontal and anterior insula | L Orbitofrontal L Insula L superior temporal gyrus resection | gliosis | Engel IID@24 months |
| TJU14 F | extensive encephalomalacia in bilateral anterioinferior frontal lobes, prior craniotomy | N/A | L orbitofrontal neocortex | L Frontal resection | gliosis | Engel IIB@36 months |
| TJU15 M | Prior craniotomy and resection of left insular cavernoma | N/A | L anterior inferior insula | L insula resection and temporal operculectomy | CavMal | Engel IC@36 months |
| TJU16 F | Prior right ATL, right hemisphere atrophy, with frontotemproparietal polymicrogyria | N/A | R amygdala and insula | R temporal and insula resection | gliosis | Engel II@18 months |
| TJU17 M | Prior craniotomy with clipping of aneurysms and encephalomalacia in bifrontal frontal lobes and righttemporal at amygdala and anterior corpus callosum. | R temporal | R hippocampus and frontal lobe | R Temporal Lobectomy, R modified Frontal Lobe Resection | gliosis | Engel IV@36 months |
| TJU18 F | Possible multiple FCDs in the right hemisphere, and left frontal lobe | N/A | R Cingulate gyrus, R SMA | R Frontal resection | gliosis | Engel IIIA@24 months |
| TJU19 M | Cerebral volume loss, flattening of hippocampal heads R>L | bitemporal R>L | right>left hippocampus | ATL | gliosis | Engel IA@18 months |
| TJU20 F | Negative | bitemporal R>L | L. temporal pole | L ATL | gliosis | Engel IVB@48 months |
| TJU21 F | abnormal signal in right external capsule | R temporal | R ant. inf. insula R basal temporal, R MT | R ATL and R insular R resection | gliosis | Engel IIB@18 months |
| TJU22 M | Prior R ATL in location of CavMal non-specific T2/ FLAIR hyperintensities | R temporal | R insula and lateral neocortex, R orbitofrontal region | R insula resection, R orbitofrontal resection | N/A | Engel IV@20 months |
| TJU23 F | Non-specific T2/FLAIR hyperintensities | L>R temporal | L anterior and basal temporal lobe | L ATL | gliosis | Engel IB@18 months |
| TJU24 F | Negative | L temporal | L hippocampus | L ATL | Gliosis | Engel IA@18 months |
| TJU25 M | Negative | L temporal | R hippocampus | R ATL | N/A | Engel IA@18 months |
| TJU26 F | Non-specific T2/FLAIR hyperintensities | non revealing | R amygdala and hippocampus | R MT LITT | N/A | Engel IIIA@18 months |
| TJU27 M | Prior L ATL | N/A | L piriform cortex and insula, bilateral frontal | Extended Left ATL. | gliosis | Engel IIB@18 months |
| TJU28 F | Prior left frontal LITT, right periatrial gray matter heterotopia. | L frontal and temporal | L precuneus | L parietal lobectomy | gliosis | Engel II@18 months |
| TJU29 M | Negative | L temporal | L hippocampus | L MT LITT | N/A | Engel IV@18 months |
| ZJU64 F | Right temporal heterotopia | right temporal | Right temporal and occipital | Right temporal and occipital resection | FCDIIb | Engel la@80 months |
| ZJU66 F | Focal cortical dysplasia in the lateral cortex of the left temporal lobe | right parietal | Right frontal lobe | Right frontal lobe resection | FCD IIb | Engel la@68 months |
| ZJU68 M | Left Frontal heterotopia | left frontal | Left Frontal lobe | Left Frontal lobe resection | Gliosis | Engel la@78 months |
| ZJU70 F | Focal cortical dysplasia in the left frontal lobe | bilateral pre- and post central gyrus | Left Frontal lobe | Left Frontal FCD resection | FCD IIa | Engel 1c@78 months |
| ZJU71 M | Irregular morphology of the hippocampus left | right parietal and temporal | Left Frontal lobe | Left Frontal lobe resection | FCD I | Engel Ia@76 months |
| ZJU72 M | Gray matter thickening in the left superior temporal gyrus | none | Left temporal lobe | Left ATL | Gliosis | Engel Ic@79 months |
| ZJU74 M | Focal cortical dysplasia in the left parietal | bilateral parietal and temporal L>R | Left parietal lobe | Left parietal lobe resection | FCD IIa | Engel IIc@24 months |
| ZJU77 M | Right hippocampal sclerosis | right temporal | Right temporal lobe | Right ATL | Hippocampal sclerosis | Engel Ia@62 months |
| ZJU78 F | Focal cortical dysplasia in the left post-central gyrus | none | Left parietal lobe | Left parietal lobe resection | FCD IIb | Engel la@42 months |
| ZJU84 M | Focal cortical dysplasia (FCD) in the right medial frontal lobe; | right frontal | Right frontal lobe | right frontal lobe resection | Gliosis | Engel IVc@18 months |
| ZJU85 M | Cortical thickening (FCD) in the right anterioir parieto-occipital sulcus | none | Right TPO | Right TPO | FCD IIa | Engel IIb@73 months |
| ZJU87 F | negative | bilateral temporal | Left temporal lobe | Left ATL | Gliosis | Engel IIIa@72 months |
| ZJU88 F | Blurred gray-white matter demarcation in the left hippocampus, left temporal lobe heterotopia | negative | Left temporal lobe | Left ATL | Pleomorphic Xanthoastrocytoma | Engel la@24 months |
| ZJU89 M | Heterotopia in the lateral wall of the right temporal horn of the lateral ventricle | right insula and prefrontal | Right frontal lobe | Right frontal lobe resection | FCD IIb | Engel I@25 months |
| ZJU90 F | left hippocampal sclerosis | left temporal | Left temporal lobe | Left ATL | Hippocampal sclerosis | Engel Ia@26 months |
| ZJU91 M | right hippocampal sclerosis, right ventricular body heterotopia | right temporal | Right temporal lobe | Right ATL | Hippocampal sclerosis | Engel Ia@64 months |
| ZJU93 F | Cortical thickening (FCD) near the right inferior temporal gyrus | right temporal | Right temporal lobe | Right temporal lobe resection | FCD Ila | Engel Ia@24 months |
| ZJU94 F | Left parietal Encephalomalacia hippocampal atrophy | left temporal | Left temporal lobe | Left temporal lobe resection | Hippocampal sclerosis | Engel Ib@60 months |
| ZJU95 F | FCD in the right middle frontal gyrus | right temporal and frontal | Right Insula | Right insula resection | FCD I | Engel la@47 months |
| ZJU97 F | FCD in the lower part of the right inferior frontal gyrus and precentral gyrus | left frontal | Left temporal lobe | Left ATL | Gliosis | Engel Ic@24 months |
| ZJU98 F | Negative | right temporal occipital | Right central sulcus | Right central sulcus resection | FCD Ila | Engel la@37 months |
| ZJU102 M | Negative | left temporal | Left temporal | Left temporal resection | FCD Ib | Engel Ia@47 months |
| ZJU104 M | negative | Negative | Left parietal lobe | Left parietal lobe resection | FCD Ib | Engel IIIa@59 months |
| ZJU107 M | FCD in the right superior temporal gyrus | Right temporal parietal | Right temporal lobe | Right ATL | FCD Ila | Engel Ia@25 months |
| ZJU108 M | Focal cortical dysplasia in the right middle frontal gyrus | Right frontal | Right frontal | Right frontal resection | FCD IIa | Engel Ia@45 months |
| ZJU109 F | Suspicious high signal in white matter of the left occipital lobe | Left occipital | Left occipital lobe | Left occipital lobe resection | Gliosis | Engel Ib@45 months |
| ZJU110 M | Focal cortical dysplasia in the right parietal lobe | Negative | right parietal lobe | right parietal lobe resection | FCD IIb | Engel Ia@48 months |
| ZJU118 F | negative | Left hemisphere | Left temporal lobe | Left ATL | nonspecific | Engel la@51 months |
| ZJU128 M | Focal cortical dysplasia in the right frontal lobe | Negative | Right frontal lobe | Right frontal lobe resection | FCD IIb | Engel IIIa@48 months |
| ZJU129 F | Widening of the left choroid fissure | Right hemisphere | Right temporal lobe | Right ATL | Gliosis | Engel IIb@46 months |
| ZJU131 F | Enlarged right amygdala (FCD) | Right temporal | Right temporal lobe | Right Amygdala hippocampus resection | FCDIb | Engel lb@60 months |
| ZJU132 F | negative | Right temporal | Right fusiform gyrus | Right ATL | Gliosis | Engel Ia@24 months |
| ZJU133 F | negative | Right temporal, frontal | Right Insula+opercula | Right insula and temporal resection | nonspecific | Engel IIIa@48 months |
| ZJU138 M | Blurred gray-white matter demarcation in the left anterior insula, (FCD) | bilateral occipital | Right Supramarginal Gyrus | Right Supramarginal Gyrus LITT | N/A | Engel IVb@40 months |
| ZJU134 F | negative | right temporal | Right cingulate cortex | Right cingulate cortex LITT | N/A | Engel Ild@47 months |
| ZJU136 M | Right hippocampal sclerosis | right temporal | Right temporal lobe | Right ATL | Hippocampal sclerosis | Engel Ia@24 months |
| ZJU139 M | Negative | right temporal and frontal | Right temporal lobe | Right ATL | Gliosis | Engel la@29 months |
| ZJU143 M | FCD in the left superior parietal lobe | left cuneus and MTL | Left Superior Parietal Lobule | Left Superior Parietal Lobule LITT and resection | FCD IIb | Engel IIIa@24 months |
| ZJU144 M | Transmantle sign in right superior frontal gyrus | Pre- and post-central gyrus | Right Precentral Gyrus | Right Precentral Gyrus LITT | N/A | Engel IIIa@27 months |
| ZJU145 F | Left hippocampal sclerosis | none | Left temporal lobe | Left ATL | hippocampal sclerosis | Engel IIb@31 months |
| ZJU146 F | Possible blurred gray-white matter demarcation in the left precentral gyrus, | bilateral parietal and left temporal | Left Superior Temporal Gyrus and Supramarginal Gyrus | Left Superior Temporal Gyrus and Supramarginal Gyrus LITT | N/A | Engel IVb@34 months |
| ZJU147 M | negative | left temporal and bilateral parietal | Left posterior opercularis | Left posterior opercularis resection | FCD IIa | Engel Ia@29 months |
| ZJU153 F | Right hippocampal sclerosis | right frontotemporal | Right mesial temporal lobe | LITT | N/A | Engel la@24 months |
| ZJU157 F | Abnormal signals in the cortex of the right middle frontal gyrus, as well as on the medial surfaces of the left and right frontal lobes, and in the cortices of both occipital lobes consistent with Tubers | none | left cingulate cortex | left cingulate cortex resection | Tuberous sclerosis | Engel IVb@22 months |
| ZJU158 M | Left hippocampal atrophy and temporal lobe atrophy | none | Left mesial temporal lobe | Left ATL | Nonspecific | Engel la@24 months |
| ZJU161 F | Bilateral hippocampal atrophy and malrotation of the left hippocampus | none | Left mesial temporal lobe | Left ATL | Nonspecifc | Engel Ia@36 months |
| ZJU162 F | right frontal lobe, temporal lobe, and hippocampus atrophy | right hemisphere | Right mesial temporal lobe | Right ATL | Nonspecific | Engel lb@34 months |
| ZJU163 M | negative | left temporal parietal | Left mesial temporal lobe | Left ATL | Hippocampal sclerosis | Engel la@32 months |
| ZJU172 F | negative | left hemisphere | Left mesial temporal lobe | Left ATL | Gliosis | Engel Ia@29 months |
| ZJU174 F | negative | left mesial frontal | Left mesial frontal lobe | Left frontal resection | FCD IIЬ | Engel Ia@28 months |
| ZJU177 F | negative | left temporal parietal | Left insula+opercula | Left insula opercula resection | FCD IIa, FCD IIb | Engel Ia@27 months |
| ZJU179 M | Brain atrophy with bilateral small hippocampus | left temporal | Left mesial temporal lobe | Left ATL | Gliosis | Engel Ia@27 months |
| ZJU181 M | Focal cortical dysplasia in the left orbitofrontal gyrus and anterior insular lobe | left frontal temporal | Left insula+opercula | Left insula frontal lobe resection | Gliosis | Engel Ia@24 months |
| ZJU186 F | negative | negative | Left insula+opercula | Left insula opercula LITT | N/A | Engel Illa@27 months |
| ZJU189 M | FCD in the left inferior frontal gyrus | right temporal and parietal | Left Inferior Frontal Gyrus | Left Inferior Frontal Gyrus resection | FCD Ila | Engel la@24 months |
| ZJU190 F | negative | negative | Right insula and post-central gyrus | Right insula and post-central gyrus resection | FCD | Engel Ila@18 months |
| ZJU169 F | FCD in the right insula | right frototemporal juntion | Right insula and opercula | Right insula and frontal lobe resection | FCDIIa | Engel IVb@19 months |
| ZJU171 F | bilateral periventricular heterotopia, bilateral hippocampal atrophy R>L | N/A | Right MT | Right MT LITT | N/A | Engel IIIa@ 24 months |
| ZJU192 F | Abnormal T2/FLAIR signals in right parietal and insula, hippocampal sclerosis, and bilateral periventricular regions | N/A | Right MT | Right ATL | hippocampal sclerosis | Engel IIa@ 18 months |
| ZJU193 F | negative | right parietal, right posterior cingulate and left occipital | Right precuneus | Right parietal lobe resection | LEAT | Engel la@ 18 months |
| ZJU196 F | Encephalomalacia in left hippocampus, posterior cingulate gyrus, splenium of corpus callosum, and occipital lobe | N/A | Left MT | Left ATL | Gliosis | Engel IIа@18 months |
| ZJU198 F | Possible thickening of the right middle frontal gyrus | Right frontal parietal junction | Right middle frontal gyrus | Right frontal resection | Gliosis | Engel IVa@21 months |
| ZJU200 F | Right frontoparietal FCD | none | Right precentral gyrus and SMA | Right frontal lobe resection | FCDIIb | Engel la@18 months |
| ZJU202 F | Left mesial-temporal sclerosis, atrophic left parietal lobe. | Left parietal and temporal | Left MT | Left ATL | hippocampal sclerosis | Engel Ila@19 months |
| ZJU204 F | negative | left frontal | Left frontal | Left frontal resection | FCDI | Engel IVb@20 months |
| ZJU207 M | negative | right inferior temporal | Right MT | Right ATL | Gliosis | Engel IIb@24 months |
| ZJU208 F | negative | bilateral posterior temporal | Right MT | Right ATL | FCD Ia | Engel Ia@24 months |
| ZJU212 F | negative | bilateral parietal | Left superior frontal | Left frontal lobe resection | FCD Ila | Engel IIa@24 months |
| ZJU224 F | negative | none | Right anterior temporal | Right ATL | hippocampal sclerosis | Engel Ila@18 months |
| ZJU226 M | negative | right frontoparietal junction | Right frontal lobe | Right frontal lobe resection | FCD IIa | Engel la@21 months |
| ZJU227 F | negative | right temporal | Right anterior temporal | Right ATL | FCD Ila | Engel Ib@18 months |
| ZJU232 M | right frontal encephalocele, bilateral frontal polymicrogyria | right temporal orbitofrontal cingulate | Right frontal | Right frontal lobe resection | gliosis | Engel IVa@19 months |

**Table e2: Patient Characteristics by Source Institution.** Abbreviations: LITT = laser interstitial thermal therapy; MCD = malformation of cortical development; MTS = mesial-temporal sclerosis; SOZ = seizure onset zone. **Note:** Engel > 3 outcomes are utilized as a proxy for Class IV. Percentages are calculated within each respective cohort (UCLA N=7; TJU N=42; ZJU N=72).

| **Characteristic** | **Total Cohort, n (% of site n)** | **Engel > 1, n (% of site n)** | **Engel > 3, n (% of site n)** |
| --- | --- | --- | --- |
| **UCLA Cohort (n=7)** | | | |
| **Sex** |  |  |  |
| Female | 4 (57.1%) | 2 (28.6%) | 1 (14.3%) |
| Male | 3 (42.9%) | 2 (28.6%) | 1 (14.3%) |
| **Age** |  |  |  |
| Adult (≥21 y/o) | 6 (85.7%) | 4 (57.1%) | 2 (28.6%) |
| Pediatric (<21 y/o) | 1 (14.3%) | 0 (0.0%) | 0 (0.0%) |
| **Lesional status (MRI only)** |  |  |  |
| Non-lesional | 2 (28.6%) | 1 (14.3%) | 1 (14.3%) |
| Lesional | 5 (71.4%) | 3 (42.9%) | 1 (14.3%) |
| **Lesional status** |  |  |  |
| Non-lesional | 1 (14.3%) | 1 (14.3%) | 1 (14.3%) |
| Lesional | 6 (85.7%) | 3 (42.9%) | 1 (14.3%) |
| **Seizure onset zone** |  |  |  |
| Mesial-temporal | 4 (57.1%) | 2 (28.6%) | 0 (0.0%) |
| Mesial-temporal & neocortical | 2 (28.6%) | 1 (14.3%) | 1 (14.3%) |
| Neocortical | 1 (14.3%) | 1 (14.3%) | 1 (14.3%) |
| **Surgery type** |  |  |  |
| Resection | 6 (85.7%) | 3 (42.9%) | 2 (28.6%) |
| LITT | 1 (14.3%) | 1 (14.3%) | 0 (0.0%) |
| **Surgery history** |  |  |  |
| Initial surgery | 7 (100.0%) | 4 (57.1%) | 2 (28.6%) |
| **Mesial-temporal sclerosis** |  |  |  |
| No MTS | 4 (57.1%) | 2 (28.6%) | 2 (28.6%) |
| MTS present | 3 (42.9%) | 2 (28.6%) | 0 (0.0%) |
| **Malformation of cortical development** |  |  |  |
| No MCD | 5 (71.4%) | 4 (57.1%) | 2 (28.6%) |
| MCD present | 2 (28.6%) | 0 (0.0%) | 0 (0.0%) |
| **TJU Cohort (n=42)** | | | |
| **Sex** |  |  |  |
| Female | 19 (45.2%) | 10 (23.8%) | 3 (7.1%) |
| Male | 23 (54.8%) | 11 (26.2%) | 7 (16.7%) |
| **Age** |  |  |  |
| Adult (≥21 y/o) | 39 (92.9%) | 20 (47.6%) | 10 (23.8%) |
| Pediatric (<21 y/o) | 3 (7.1%) | 1 (2.4%) | 0 (0.0%) |
| **Lesional status (MRI only)** |  |  |  |
| Non-lesional | 20 (47.6%) | 6 (14.3%) | 3 (7.1%) |
| Lesional | 22 (52.4%) | 15 (35.7%) | 7 (16.7%) |
| **Lesional status** |  |  |  |
| Non-lesional | 16 (38.1%) | 5 (11.9%) | 2 (4.8%) |
| Lesional | 26 (61.9%) | 16 (38.1%) | 8 (19.0%) |
| **Seizure onset zone** |  |  |  |
| Mesial-temporal | 13 (31.0%) | 3 (7.1%) | 1 (2.4%) |
| Mesial-temporal & neocortical | 10 (23.8%) | 7 (16.7%) | 5 (11.9%) |
| Neocortical | 19 (45.2%) | 11 (26.2%) | 4 (9.5%) |
| **Surgery type** |  |  |  |
| Resection | 37 (88.1%) | 17 (40.5%) | 8 (19.0%) |
| LITT | 5 (11.9%) | 4 (9.5%) | 2 (4.8%) |
| **Surgery history** |  |  |  |
| Initial surgery | 29 (69.0%) | 11 (26.2%) | 5 (11.9%) |
| Reoperation | 13 (31.0%) | 10 (23.8%) | 5 (11.9%) |
| **Mesial-temporal sclerosis** |  |  |  |
| No MTS | 41 (97.6%) | 20 (47.6%) | 9 (21.4%) |
| MTS present | 1 (2.4%) | 1 (2.4%) | 1 (2.4%) |
| **Malformation of cortical development** |  |  |  |
| No MCD | 33 (78.6%) | 16 (38.1%) | 9 (21.4%) |
| MCD present | 9 (21.4%) | 5 (11.9%) | 1 (2.4%) |
| **ZJU Cohort (n=72)** | | | |
| **Sex** |  |  |  |
| Female | 43 (59.7%) | 18 (25.0%) | 5 (6.9%) |
| Male | 29 (40.3%) | 10 (13.9%) | 3 (4.2%) |
| **Age** |  |  |  |
| Adult (≥21 y/o) | 44 (61.1%) | 23 (31.9%) | 6 (8.3%) |
| Pediatric (<21 y/o) | 28 (38.9%) | 5 (6.9%) | 2 (2.8%) |
| **Lesional status (MRI only)** |  |  |  |
| Non-lesional | 29 (40.3%) | 13 (18.1%) | 3 (4.2%) |
| Lesional | 43 (59.7%) | 15 (20.8%) | 5 (6.9%) |
| **Lesional status** |  |  |  |
| Non-lesional | 14 (19.4%) | 7 (9.7%) | 1 (1.4%) |
| Lesional | 58 (80.6%) | 21 (29.2%) | 7 (9.7%) |
| **Seizure onset zone** |  |  |  |
| Mesial-temporal | 28 (38.9%) | 8 (11.1%) | 0 (0.0%) |
| Mesial-temporal & neocortical | 2 (2.8%) | 0 (0.0%) | 0 (0.0%) |
| Neocortical | 42 (58.3%) | 20 (27.8%) | 8 (11.1%) |
| **Surgery type** |  |  |  |
| Resection | 64 (88.9%) | 21 (29.2%) | 6 (8.3%) |
| LITT | 8 (11.1%) | 7 (9.7%) | 2 (2.8%) |
| **Surgery history** |  |  |  |
| Initial surgery | 72 (100.0%) | 28 (38.9%) | 8 (11.1%) |
| **Mesial-temporal sclerosis** |  |  |  |
| No MTS | 61 (84.7%) | 24 (33.3%) | 8 (11.1%) |
| MTS present | 11 (15.3%) | 4 (5.6%) | 0 (0.0%) |
| **Malformation of cortical development** |  |  |  |
| No MCD | 30 (41.7%) | 12 (16.7%) | 1 (1.4%) |
| MCD present | 42 (58.3%) | 16 (22.2%) | 7 (9.7%) |

**Table e3 legend.** Calibration of the 10-seed CNN ensemble in internal 5-fold cross-validation and geographic external US validation model, trained on ZJU [N = 72] and applied without retraining. O/E = observed-to-expected event ratio (ideal 1; > 1 indicates under-prediction), with Riley 95% CI and ordinary bootstrap 95% CI. Calibration intercept (ideal 0) and slope (ideal 1) from maximum-likelihood logistic regression on the logit of the predicted probability, with Wald 95% CIs. Brier score (ideal 0) and scaled Brier score (1 − Brier/[π(1 − π)]; 0 = no better than the observed event rate, 1 = perfect) with 95% CIs from 2,000 ordinary patient-level bootstrap resamples. (b) Class-weight corrected: ln(w₁/w₀) subtracted from each seed’s logit before averaging (internal w₁/w₀ = 1.256–1.310 per seed-fold; external 1.571). (c1, c2) Logistic recalibration parameters estimated per seed on ZJU out-of-fold development predictions and applied unchanged to US predictions before averaging. Internal recalibration was not performed (apparent by construction). Abbreviations: CI = confidence interval; CNN = convolutional neural network; E = expected events; O = observed surgical failures; ZJU = Zhejiang University cohort.

| **Validation cohort & prediction version** | **N** | **Observed events, O (rate)** | **Expected events, E = Σp̂ (mean risk)** | **O/E (Riley 95% CI) [bootstrap 95% CI]** | **Calibration intercept (95% CI)** | **Calibration slope (95% CI)** | **Brier score (95% CI)** | **Scaled Brier (95% CI)** |
| --- | --- | --- | --- | --- | --- | --- | --- | --- |
| **Internal 5-fold cross-validation model (N = 121; observed event rate = 0.438)** | | | | | | | | |
| (a) Original CNN outputs | 121 | 53 (0.438) | 57.7 (0.477) | 0.92 (0.75 to 1.12) [0.74 to 1.10] | −0.23 (−0.66 to 0.20) | 0.47 (0.20 to 0.74) | 0.235 (0.190 to 0.279) | 0.045 (−0.146 to 0.225) |
| (b) Class-weight corrected | 121 | 53 (0.438) | 54.1 (0.447) | 0.98 (0.80 to 1.20) [0.79 to 1.18] | −0.05 (−0.48 to 0.38) | 0.47 (0.20 to 0.74) | 0.231 (0.185 to 0.276) | 0.060 (−0.125 to 0.239) |
| **External US validation model (N = 49; observed event rate = 0.510)** | | | | | | | | |
| (a) Original CNN outputs | 49 | 25 (0.510) | 21.1 (0.430) | 1.19 (0.90 to 1.56) [0.88 to 1.50] | 0.38 (−0.23 to 0.99) | 0.82 (0.09 to 1.56) | 0.231 (0.179 to 0.284) | 0.076 (−0.190 to 0.263) |
| (b) Class-weight corrected | 49 | 25 (0.510) | 17.9 (0.365) | 1.40 (1.06 to 1.84) [1.03 to 1.78] | 0.70 (0.09 to 1.30) | 0.86 (0.10 to 1.61) | 0.244 (0.186 to 0.304) | 0.022 (−0.288 to 0.232) |
| (c1) Recalibrated on ZJU: intercept + slope | 49 | 25 (0.510) | 19.4 (0.396) | 1.29 (0.98 to 1.70) [0.93 to 1.64] | 0.47 (−0.10 to 1.03) | 1.60 (−1.69 to 4.90) | 0.259 (0.226 to 0.290) | −0.035 (−0.269 to 0.046) |
| (c2) Recalibrated on ZJU: intercept only | 49 | 25 (0.510) | 17.2 (0.351) | 1.45 (1.11 to 1.91) [1.08 to 1.84] | 0.76 (0.16 to 1.36) | 0.97 (0.16 to 1.78) | 0.245 (0.186 to 0.305) | 0.021 (−0.311 to 0.231) |

**eFigures**

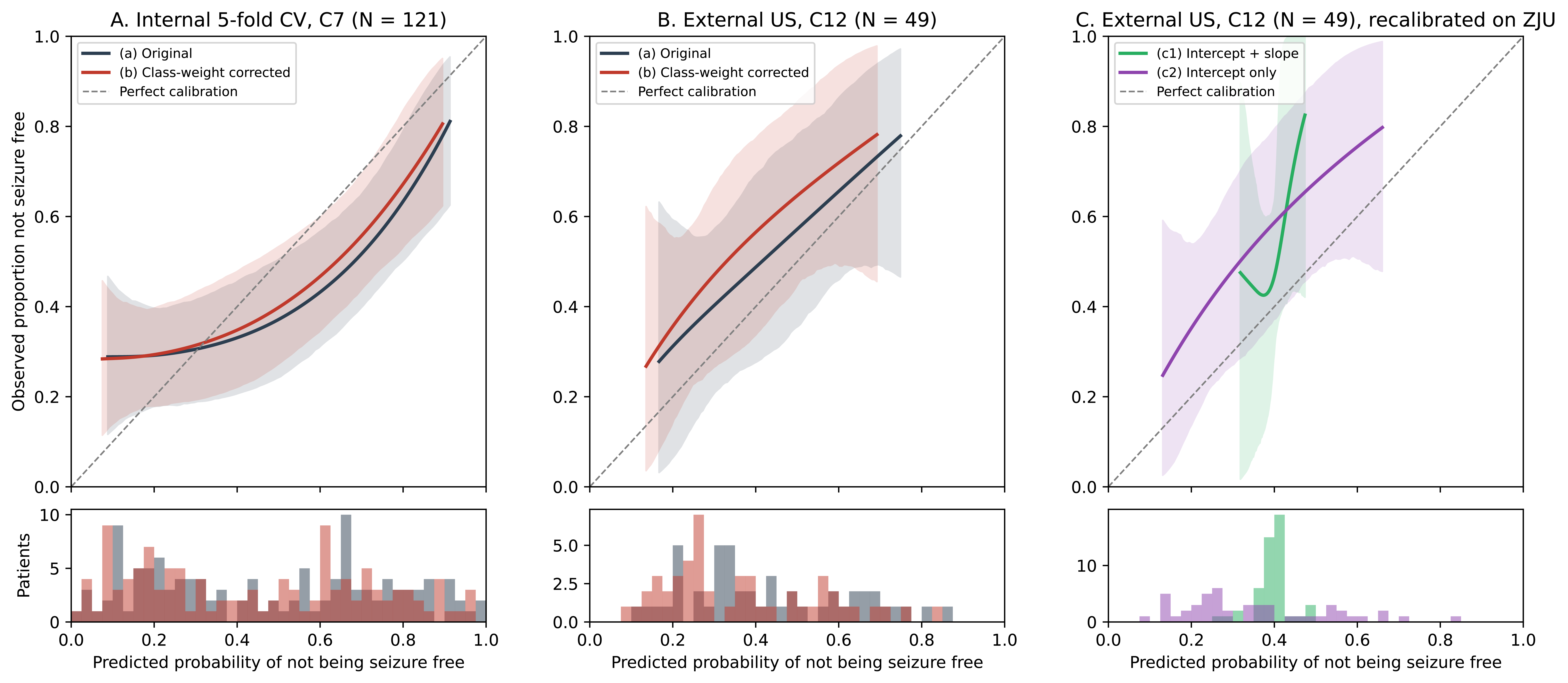
**Figure e1. Probability Calibration Curves of the 10-Seed CNN Ensemble Across Internal and External Validation.** Calibration curves (top panels) were estimated by logistic regression of postsurgical seizure failure (Engel class > I) on a 3-knot restricted cubic spline of the linear predictor (LP = ln[p̂/(1 − p̂)], knots at the 10th, 50th and 90th percentiles), plotted between the 5th and 95th percentiles of predicted risk, with pointwise 95% confidence bands from 2,000 ordinary patient-level bootstrap resamples. The dashed diagonal line indicates perfect calibration; curves above the line indicate under-prediction and curves below it over-prediction. Lower panels display histograms of patient-level predicted probabilities. (A) Internal 5-fold cross-validation model (N = 121; O = 53): out-of-fold 10-seed ensemble predictions for (a) original unadjusted outputs (dark blue) and (b) class-weight-corrected outputs (red; the training-set log-odds shift ln[w₁/w₀] subtracted from each seed-fold logit before averaging). (B) Geographic external US validation model (N = 49; O = 25): models trained on the ZJU development cohort (N = 72; O = 28) and applied without retraining to the US cohort (UCLA N = 7, TJU N = 42), for (a) original (dark blue) and (b) class-weight-corrected (red) ensemble predictions. (C) External US validation model (N = 49), recalibrated on ZJU: US predictions after logistic recalibration estimated strictly on ZJU out-of-fold development predictions, using (c1) intercept plus slope (logit P(y = 1) = a + b · LP; green) and (c2) intercept only (logit P(y = 1) = a + LP; purple). Complete calibration metrics are given in Table e3. Abbreviations: CI = confidence interval; CNN = convolutional neural network; E = expected events (∑p̂*i*); LP = linear predictor; O = observed surgical failures; O/E = observed-to-expected event ratio; ZJU = Zhejiang University cohort.

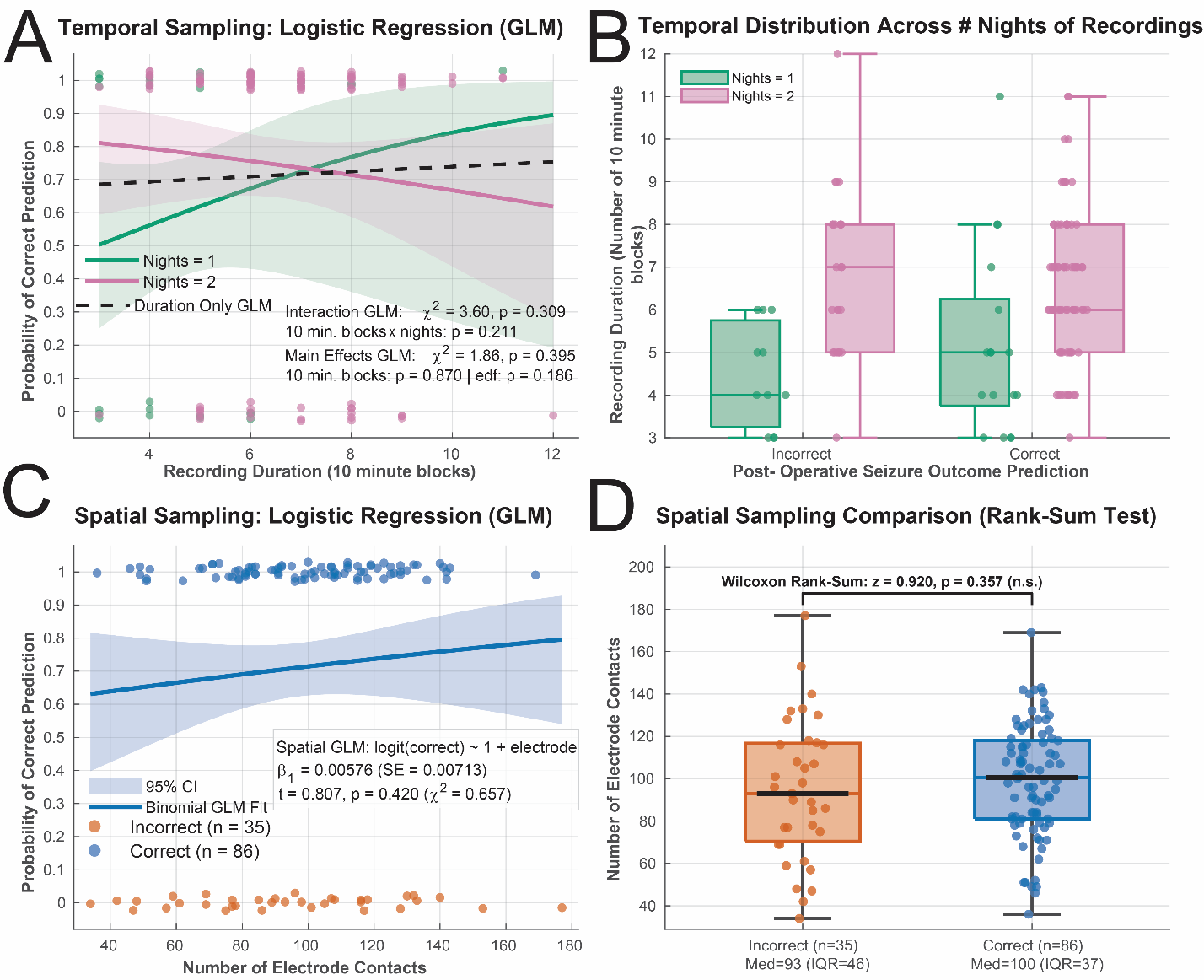

**Figure e2. Absence of temporal and spatial iEEG sampling confounding on 3-branch CNN classification accuracy of labeling post-operative non-seizure freedom.** (A) Generalized linear model (GLM) models showing no association between recording duration (number of 10 minute “blocks”), and number of nights of NREM iEEG sampled (1 night [green] vs. 2 nights [magenta]), and the probability of correct outcome classification (interaction GLM χ² = 3.60, p = 0.309, “blocks” × nights p = 0.211; main-effects GLM χ² = 1.86, p = 0.395, “blocks” p = 0.870, nights p = 0.186). (B) Distribution of recording duration (“blocks”) across Incorrect and Correct post-operative seizure outcome predictions stratified by the number of nights of recording analyzed (1 [green] vs. 2 [magenta]). (C) Spatial logistic regression (logit[correct] ~ 1 + electrode; blue line ± 95% CI) demonstrating no relationship between total electrode contacts with at least one HFO/IES and classification accuracy (β₁ = 0.00576, SE = 0.00713, t = 0.807, p = 0.420, χ² = 0.657). (D) Implanted electrode contacts counts did not differ between Incorrect (n = 35; median = 93, IQR = 46) and Correct (n = 86; median = 100, IQR = 37) predictions (Wilcoxon rank-sum z = 0.920, p = 0.357, n.s.).
